# Modeling Temperature Effects on Seasonal *Aedes aegypti* Dynamics Using Time-Delayed Life-History Traits

**DOI:** 10.64898/2026.12.04.26369600

**Authors:** Nusrat Tabassum, Elizabet L. Estallo, Francisco F. Ludueña-Almeida, Michael A. Robert

## Abstract

Mosquito population dynamics are influenced by environmental variability. Temperature in particular regulates key physiological processes in mosquitoes such as development, survival, and reproduction. Most temperature-driven mathematical models assume that mosquito life history traits respond to changes in temperature instantaneously. However, biological processes such as development and maturation may involve inherent biological delays. Previous empirical studies have reported delayed increases in mosquito abundance following favorable climatic conditions. To address these delayed thermal effects, we developed a stage-structured model that explicitly incorporates time delays in six temperature-dependent life-history parameters of *Aedes aegypti*. The model considers seasonal temperature fluctuations and ovitrap data or the number of *Aedes aegypti* eggs from Córdoba, Argentina, collected between 2009 and 2013. We estimated fixed delays for each parameter over the study period and estimated density-dependent juvenile mortality by fitting the ovitrap data. We also computed a periodic basic offspring number (*R*_0_(*t*)) driven by the seasonal temperature, and performed a sensitivity analysis of the basic offspring number. Our results indicate that mosquito life-history traits respond to observed temperature with a lag of approximately 0–6 weeks, with inter-annual variations. Among the different models with various combinations of delays, the model incorporating delays in hatching rate or developmental rate has the lowest Corrected Akaike Information Criterion (AICc). The proposed framework provides a mechanistic representation of how past temperature influences seasonal mosquito abundance and development over time. Our model may also help inform early warning signals and the timing of vector control measures.

## 2. Introduction

Mosquitoes are among the most significant arthropod vectors worldwide, responsible for transmitting pathogens to humans and wildlife. They transmit pathogens that cause a wide range of diseases including malaria, dengue, Zika, West Nile virus, chikungunya, yellow fever and more [1–3]. Dengue emergence in particular has increased substantially over the past several decades across tropical and warm temperate regions [3–5]. The geographic range of *Aedes aegypti*, the primary vector of dengue virus (DENV), has expanded globally due to rapid urbanization, globalization, and climate change [1, 4, 5]. Climate change often creates favorable conditions for mosquito establishment into new regions and seasonal persistence [5, 6]. As a result, many regions that historically experienced no or low transmission of DENV are now reporting recurring outbreaks [3, 4].

As ectotherms, the development and survival of mosquitoes at all life stages are directly and nonlinearly shaped by temperature [6–8]. Laboratory and field studies indicate that development is minimal below 10-15°C and declines sharply above 35-40°C [6, 7, 9]. Within this favorable range, development rates increase with temperature and typically peak near 28-32°C [6]. Mosquitoes complete their life cycle more rapidly in this optimal thermal range. Mosquito life cycle has four distinct stages: egg, larva, pupa, and adult [8]. Female *Ae. aegypti* typically lay eggs along the inner walls of water-holding containers such as buckets, tires, and other artificial habitats, in batches of roughly 50-150 eggs per gonotrophic cycle [8, 10]. *Aedes aegypti* eggs are resistant to desiccation and can remain viable above the water surface until submerged in the water [8]. Under warm and favorable conditions (approximately 25-30°C), *Ae. aegypti* eggs usually hatch within about 2-7 days after submerging in water [11]. The larval stage typically lasts about 5-10 days, depending on temperature, food availability, and larval population density [7]. After larvae transforms into pupae, the pupal stage is relatively short, usually lasting 2-3 days, after which adults emerge [7]. Adult females mate soon after emergence and require a blood meal for egg development.Adult females can begin laying eggs roughly 2–4 days after a blood meal [8]. In addition to blood, *Ae. aegypti* also feeds on plant sugars such as nectar: newly emerged females are as likely to take a sugar meal as a blood meal, while females that have completed a gonotrophic cycle prefer blood [12], and sugar feeding increases where flowering plants are abundant [13]. As a result, the full life cycle can be completed in approximately 2-3 weeks under favorable conditions but may be extended under cooler or resource-limited environments [14]. In temperate regions, the duration of this transition (from egg to adult) is highly variable, typically ranging from 7 to 14 days during the summer [9]. However, this development can take longer in winter, when cooler and drier conditions may extend the egg stage [9]. Under natural winter conditions in temperate Argentina, larva-to-adult development can take up to about 100 days [15]. In Córdoba, the vector was thought to overwinter mainly as eggs, with no oviposition during the cold season [16, 17]. However, in winter 2024 all life stages (eggs, larvae, pupae and adults) were found active inside homes [18], indicating that indoor environments allow *Ae. aegypti* to keep developing year-round.

The thermal environment experienced during immature developmental stages impact the adult phenotype: larval rearing temperature affects adult body size, longevity, blood-feeding behaviour and fecundity in both *Culex* and *Aedes* [19, 20], and these carry-over effects from the larval environment in turn impact vectorial capacity [21]. The oviposition of a female at any time is therefore the result of a reproductive output that reflects conditions a generation earlier, whereas adult mortality responds more directly to current conditions [**?**], although larval thermal history can also carry over into adult survival [20].

Although temperature drives multiple life history stages of the mosquito population, not all effects of temperature are instantaneous. That is, life history traits may have delayed responses to temperature, but these delays are often excluded from mathematical models. In most population models of *Ae. aegypti*, life history parameters are evaluated at the concurrent temperature. Otero et al. [22] developed a stochastic stage-structured model for *Ae. aegypti* in Buenos Aires, Argentina, in which temperature-dependent development and mortality rates are instantaneous, and later extended it to include spatial dispersal [23]. Yang et al. [24] estimated temperature-dependent oviposition, development and mortality rates for *Ae. aegypti* from laboratory experiments and incorporated them into a population model with no time lag. Simoy et al. [25] developed a four-stage matrix population model parameterized at each temperature between 5 and 30°C, and Jackson et al. [26] incorporated temperature into three life history parameters for *Ae. aegypti*. In each of these models the rates at a given time depend only on the temperature at that time, yet development from egg to adult takes days to weeks. This development time introduces delays between environmental changes and observed mosquito abundance.

Previous studies have used many types of delay to incorporate the effects of temperature on mosquito development into population models. A two-stage distributed-delay model was developed using a general delay kernel to represent the temperature-driven maturation process, and analyzed using the Dirac delta function and the Gamma distribution [27]. Time delays have also been incorporated into the classical Ross-Macdonald malaria model to account for the incubation periods of the parasite within both the human host and the *Anopheles* vector [28]. Wang and Zou [29] built a stage-structured mosquito population model with periodic, temperature-dependent delays, applying it to *Ae. aegypti* using temperature data from Colombo, Sri Lanka. A constant maturation delay has also been used in single-stage mosquito recruitment equations to represent the time from fecundity to adult emergence [30–32]. Wan and Zhu [32] incorporated the impact of limited blood meal resources on mosquito reproduction alongside the maturation delay. Ewing et al. [33] built a temperature-dependent DDE model for the temperate mosquito *Culex pipiens*, modeling how varying temperatures affect the duration and survival of each life stage as well as diapause behavior.

In this study, we investigate *Ae. aegypti* population dynamics from Córdoba, Argentina. *Ae. aegypti* was historically widely distributed across the temperate and subtropical regions of Argentina in the early twentieth century, but was declared eliminated from the country by 1963 following intensive continental control campaigns [16]. But after three decades of absence, *Ae. aegypti* was detected again in the province of Córdoba in 1995 and officially recorded in Córdoba city in 1996 [16]. Since its reintroduction, *Ae. aegypti* has become established in the urban environment. The city reported its first autochthonous dengue outbreak in 2009, followed by major epidemics in 2013, 2015, and 2016, with large outbreaks occurring in 2020, 2023, and 2024 [16]. Entomological surveillance in Córdoba has documented seasonal patterns in mosquito abundance, with ovitrap data rising during the warm months and declining during cooler periods [16, 34]. Winter persistence of *Ae. aegypti* in Córdoba is largely driven by desiccation-resistant eggs and urban thermal refuges that protect the population from dying out [35]; however, in 2024, *Ae. aegypti* activity in all life stages was detected for the first time during the winter month [36].

In this work, we develop a stage-structured model to analyze the biological processes of mosquitos that depend on past temperatures. We estimate the delays between temperature and each biological responses of *Ae. aegypti*. The time lag between temperature and mosquito response and juvenile density-dependent mortality was estimated by fitting the model to egg abundance using weekly ovitrap data collected from Córdoba, Argentina. We compute the basic offspring number for each season to assess how the thermal conditions of each season affect the persistence of the mosquito population. We also compare models with different combinations of delays to identify which best explains the observed seasonal dynamics,

## 3. Materials and methods

### 3.1. Study site

In this study, we used data from Córdoba, Argentina (31.4*^◦^*S, 64.2*^◦^*W). Córdoba is the second-largest city in the country, with an estimated population of approximately 1.64 million [37]. The city has a warm temperate climate, characterized by a distinct warm and wet season from October to April and a dry winter [16, 38]. During warm and wet months, temperature and rainfall create a favorable climatic condition for the development and persistence of *Ae. aegypti*. Dengue transmission in Córdoba exhibits a clear seasonal pattern, and recent years have seen a notable increase in reported cases [16, 39, 40].

### 3.2. Data collection

Mosquito egg surveillance data were collected using ovitraps installed in 177 households across the city between 2009 and 2013. Each trap was inspected weekly, and the number of *Ae. aegypti* eggs was recorded. For the analysis of the model, weekly egg counts were aggregated to the city scale. Four seasonal cycles (2009-2010, 2010-2011, 2011-2012, 2012-2013) were considered in this study, with each season beginning in July and ending in June. Temperature data for the same period were obtained from the Argentine National Meteorological Service [41]. Weekly mean temperature was used to characterize the seasonal thermal variability in the model. Additional details for data included in this study are provided in [16].

### 3.3. Correlated lag analysis

Mosquito development, survival, and oviposition are temperature-dependent processes [42, 43] that may respond to temperatures experienced with a delay of days to weeks [9, 15, 20, 44]. Before incorporating delays into the mathematical model, we conduct an analysis of correlated lags to understand whether the ovitrap data show a lagged response to temperature, and at what lag responses are strongest. The results also help establish the range of lags considered for the model fitting (Section 3.7).

**Table 1:**
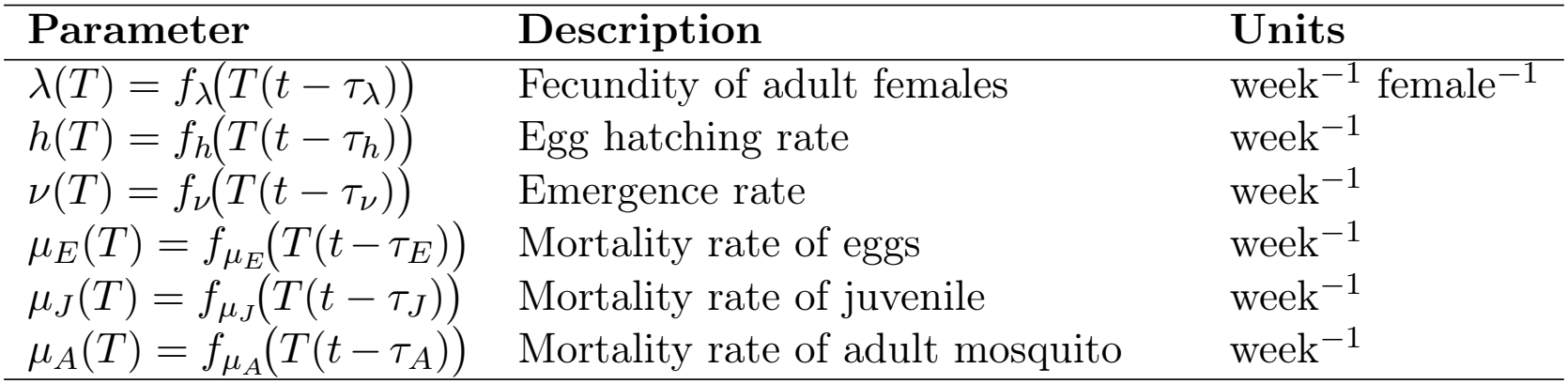
Temperature-dependent parameters (evaluated at past temperature *T* (*t − τ_i_*)).

**Table 2:**
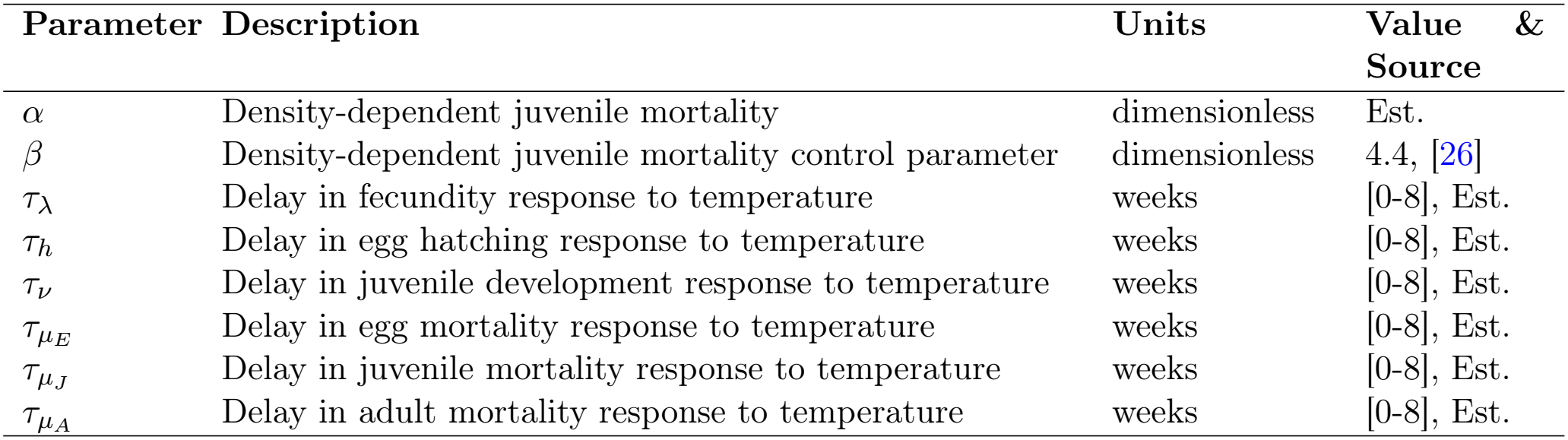
Temperature-independent parameters.

**Table 3:**
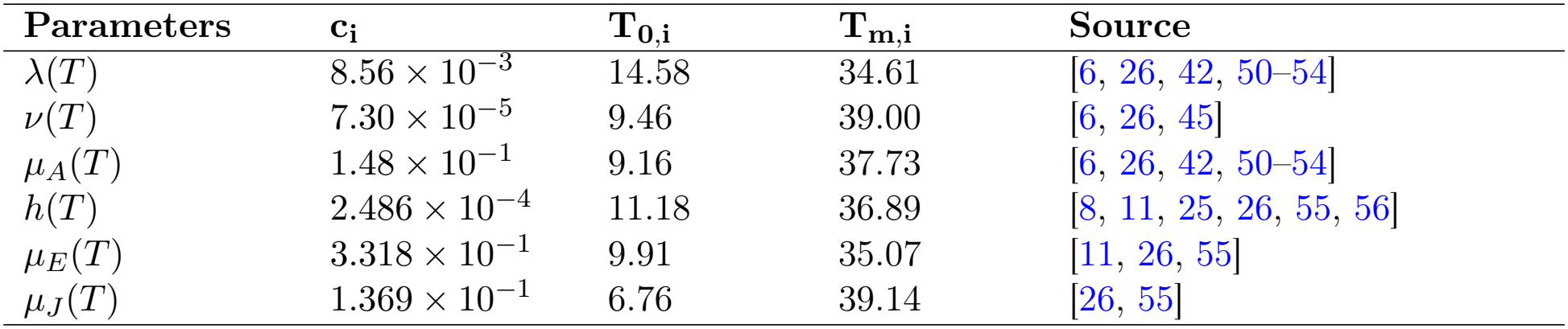
Parameter values for temperature-dependent parameter functions used in this study.

For each of the four seasons included in this study, we computed Spearman rank correlations between weekly ovitrap count data of *Ae. aegypti* and weekly mean temperature, across lags of up to ten weeks (Table 8). The upper limit of ten weeks was selected to exceed the lags previously reported for *Ae. aegypti* oviposition in Argentina, which range from three weeks for minimum temperature to six weeks for maximum temperature [34], and to span the combined duration of egg-to-adult development and the gonotrophic cycle at the cooler temperatures observed in Córdoba [9, 16, 45]. Statistical significance of the correlations was evaluated using the p-values from the Spearman rank correlation *α* = 0.05. For each season and each temperature variable, we report the lag associated with the strongest correlation together with its significance level (Table 8).

### 3.4. Mathematical model

To study the impact of temperature on mosquito biological processes, we developed a stage-structured ordinary differential equation that takes into account the egg *E*(*t*), juvenile *J*(*t*), and adult *A*(*t*) populations at time *t*, where *t* is measured in weeks. Larval and pupal stages are combined into a single juvenile class as both stages occur in the aquatic environment and are driven by similar temperature-dependent processes [46, 47]. We describe the population dynamics using the following system of equations:

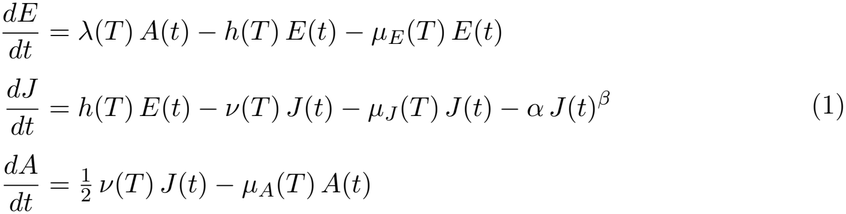

Here, *λ*(*T*) denotes the per capita temperature-dependent oviposition rate of adult females, while *h*(*T*) represents the per capita temperature-dependent hatching rate from eggs to juveniles. *ν*(*T*) is the per capita temperature-dependent emergence rate from juveniles to adults. Per capita stage-specific mortality rates are given by *µ_E_*(*T*), *µ_J_* (*T*), and *µ_A_*(*T*) for eggs, juveniles, and adults, respectively. Juvenile density-dependent mortality due to crowding is modeled by the nonlinear term *α J*(*t*)*^β^*. We include the factor 1/2 in the emergence rate for adult females to reflect the assumption that 50% of the emerging adults are female. To simplify the model, we do not explicitly model males in this work. Our model extends the framework of Jackson et al. [26], in which three life history parameters (*λ*(*T*), *µ_A_*(*T*), and *ν*(*T*)) were considered to be temperature-dependent to study seasonal mosquito abundance. In the present study, we extend this work in two ways: all six life history parameters depend on temperature, and each is evaluated at a past temperature to reflect the delay between temperature and the biological responses of mosquito.

### 3.5. Parameterization

The model incorporates six temperature-dependent life history parameters: rates of egg hatching, juvenile development, oviposition, and mortality for eggs, juveniles and adults. We adopt functional forms for each of the temperature-dependent parameters from [6]; the corresponding coefficients are taken from [26] and are listed in Table 3.

The temperature-dependent functions (Equation 2 and Equation 3) reflect the observed biological responses in laboratory and field studies. Within the thermal thresholds, oviposition, egg hatching and emergence rates increase gradually with temperature and reach a maximum limit within an optimal thermal range (Figure 1). However, as temperature approaches the upper thermal threshold, the emergence rates decrease. Following [6, 26], for *i* ∈ {*λ, h, ν*}, these rates are represented by Briére functions [48], given by

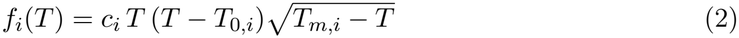

**Figure 1:**
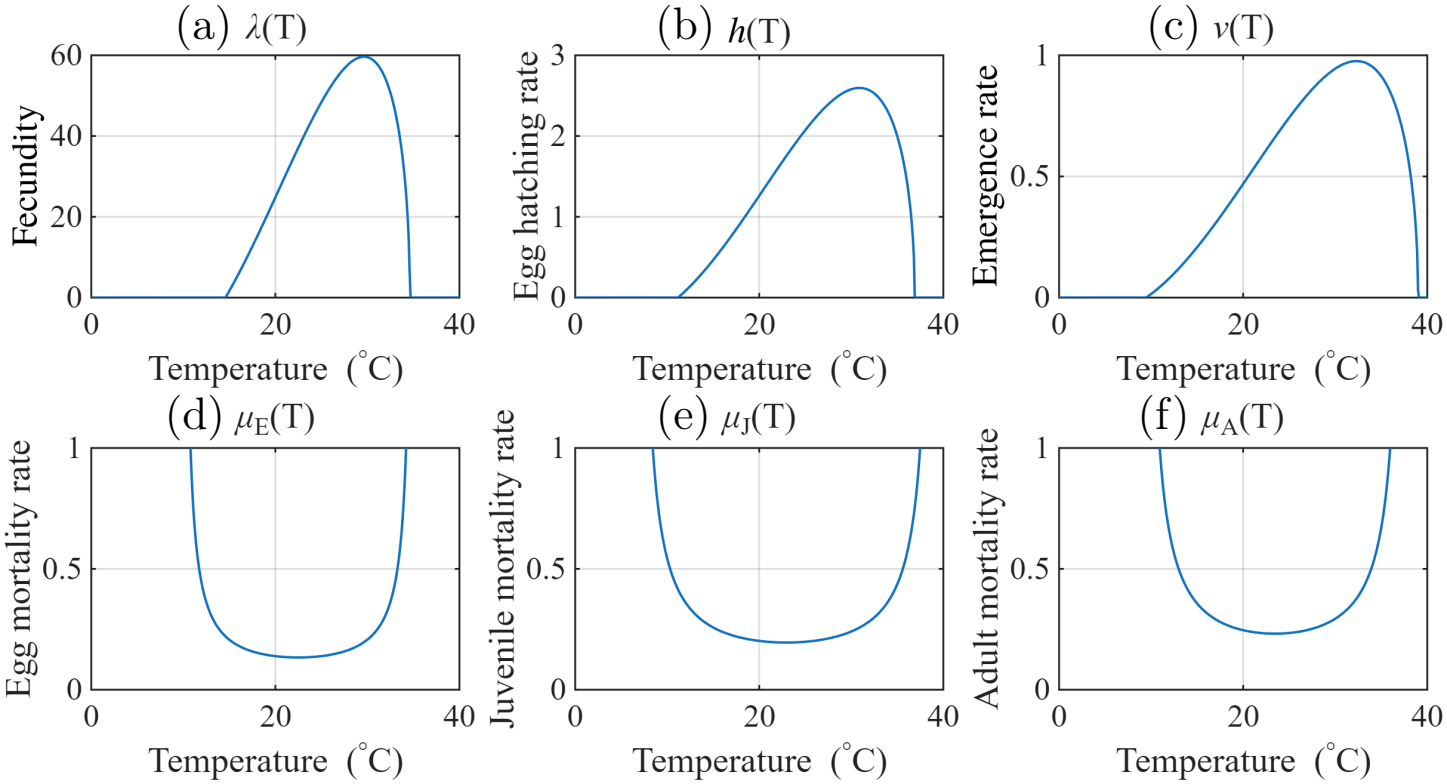
Parameter functions for per capita rate versus temperature (*^◦^*C): (a) fecundity per adult female per week (*λ*(*T*)), (b) egg hatching rate (*h*(*T*)), (c) emergence rate (*ν*(*T*)), (d) mortality rate of eggs (*µ_E_* (*T*)), (e) mortality rate of juveniles (*µ_J_* (*T*)), and (f) mortality rate of adults (*µ_A_*(*T*)). All rates are measured per week (Table 1).

Here *T*_0*,i*_ and *T_m,i_* denote the lower and upper thermal thresholds, respectively, for parameter *i*, and *c_i_* is a positive rate constant.

Expected lifespan has the same unimodal shape as the oviposition, hatching and development rates. It is highest at temperatures near the thermal optimum and decreases to zero at either threshold [6, 43, 49]. Mortality is derived from expected lifespan. Per capita mortality rate is the inverse of expected lifespan. For each stage *i* ∈ {*µ_E_, µ_J_, µ_A_*}, expected lifespan is given by

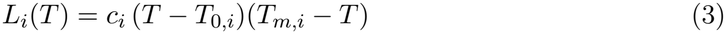

and the mortality rate is given by

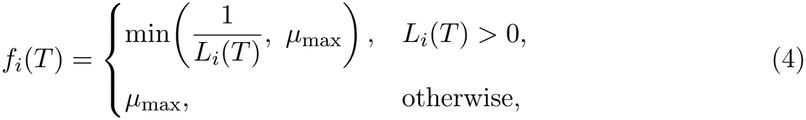

where *µ*_max_ is an upper bound on mortality corresponding to a minimum expected lifespan of one day. The coefficients *c_i_*, *T*_0*,i*_, and *T_m,i_* defining each thermal response function are listed in Table 3.

### Introducing delays

Mosquito development, survival, and oviposition respond to thermal conditions with a delay of days to weeks. To address this, we incorporate delays into each parameter function so that the value of the function at time *t* is evaluated at the temperature observed *τ_i_* weeks earlier. The resulting parameter functions are then evaluated as:

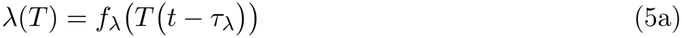

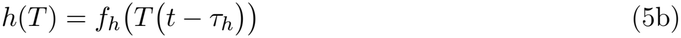

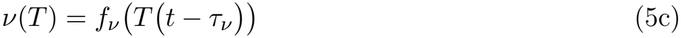

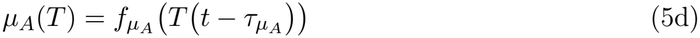

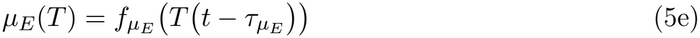

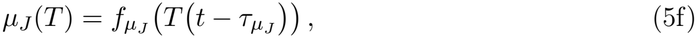

where *f_i_* denotes the corresponding thermal response function from Equations (2) and (4), and *τ_i_* is the delay associated with the biological process *i*. Because each biological processes vary in its temperature response, the delays differ between parameters. The *τ_i_* are estimated by fitting the model to the ovitrap data as described in Section 3.7.

### 3.6. Effect of the delays on the dynamics

Before fitting the model to empirical data, we examine the qualitative impact of delay mechanisms on the overall dynamics. As temperature varies seasonally, a parameter governed by conditions from prior weeks will peak asynchronously relative to current environmental forcing. To isolate this effect from environmental fluctuations, we represent temperature using a simple sinusoidal function:

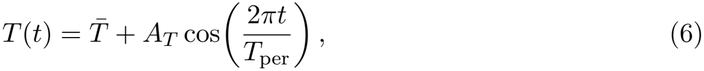

where *T̄* = 20 *^◦^*C, *A_T_* = 6 *^◦^*C, and *T*_per_ = 52 weeks, approximately similar to the annual mean and amplitude observed in Córdoba.

We first consider the scenario where all six parameters share the same delay, *τ_i_* = *τ*. Evaluating every parameter at *T* (*t* − *τ*) simply introduces a phase shift in the temperature curve. The delayed model is therefore the original model in the time variable *t^′^* = *t* − *τ*, and its annual cycle is the original one moved later by *τ* weeks. Consequently, the annual cycle is shifted uniformly by *τ* weeks without altering peak abundance, amplitude, or overall dynamics. Figure 2 shows this behavior for *τ* = 0, 2, and 4 weeks, confirming that a uniform delay simply shifts the dynamics in time.

**Figure 2:**
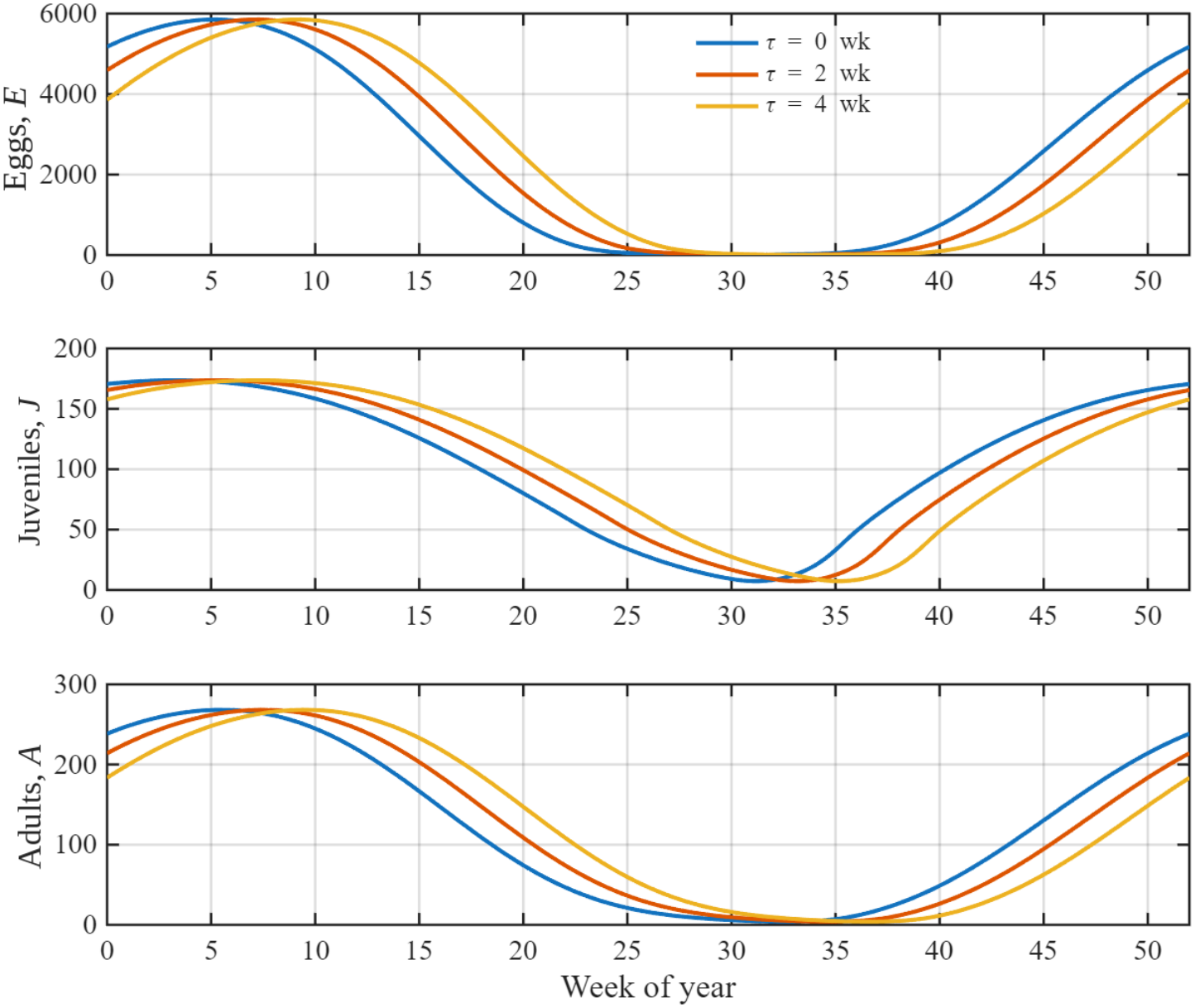
Effect of a uniform delay across all six parameters. Egg, juvenile, and adult abundances over one annual cycle under sinusoidal forcing (Eq. (6)) for *τ_i_* = *τ ∈* {0, 2, 4*}* weeks. The dynamics are invariant up to a phase shift of *τ* weeks; peak timing, amplitude, and trajectory shape remain preserved across all life stages. Week zero corresponds to the annual temperature peak.

Next, we evaluate parameter-specific sensitivity by introducing a localized delay *τ_h_* to the hatching rate *h*, while setting all other parameter delays to zero. Figure 3 illustrates the resulting egg abundance across one annual cycle as *τ_h_* increases from 0 to 4 weeks. At *τ_h_*= 4 weeks, the egg peak advances from week 5 to week 3.5, while peak abundance decreases by approximately 3%. The peak shifts earlier as hatching acts as a loss term from the compartment. As seasonal temperatures decrease, the delay evaluates *h* at previous temperatures, accelerating egg loss and driving the population into decline earlier in the season.

**Figure 3:**
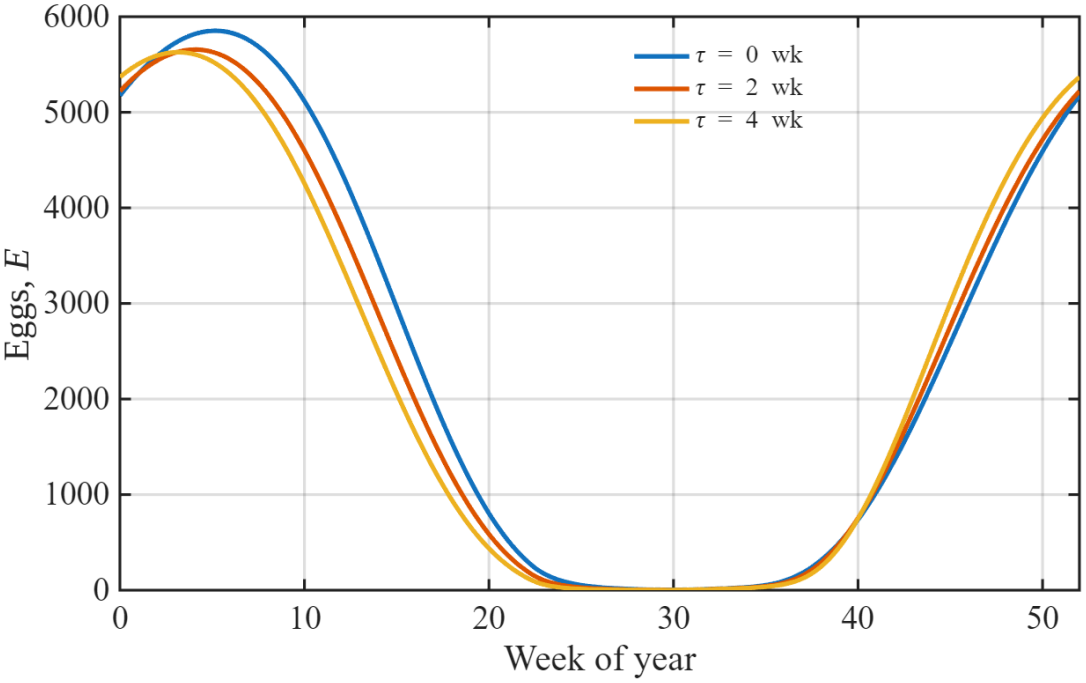
Effect of a selective delay in the hatching rate *τ_h_* on egg abundance over an annual cycle under sinusoidal temperature forcing. Increasing *τ_h_* from 0 to 4 weeks decreases peak magnitude and advances peak timing due to enhanced loss rates during seasonal cooling.

### 3.7. Parameter estimation

The correlation analysis identifies the lags at which temperature and oviposition are most strongly associated (subsection 3.3), but it does not distinguish the delays associated with each individual life history processes. Egg counts reflect oviposition, hatching, development, and mortality acting together, and each of these may respond to temperature on its own timescale. To estimate a delay for each temperature-dependent parameter separately, we fit the model to the observed egg counts and select the delays that best reproduce the observed seasonal pattern.

We use weekly ovitrap data collected in Córdoba and the corresponding weekly mean temperature data from the Argentinian National Meteorological Service (subsection 3.2). Both time series are recorded at weekly intervals, but our model is a system of continuous-time differential equations. We therefore interpolated the weekly temperature data to obtain a continuous temperature function (Figure S7).

We fit each candidate model separately to the four seasons from 2009–2010 to 2012–2013, using the interpolated temperature in that season. A candidate model is defined by which delays it estimates. The no-delay baseline estimates only the density-dependent mortality coefficient *α*, and the remaining models estimate *α* together with one or more of *τ_λ_*, *τ_h_*, *τ_ν_*, *τ_µE_*, *τ_µJ_* and *τ_µA_*, individually and in combination. The full candidate set is given in Table 4.

**Table 4:** ΔAICc values for candidate delay models in each season. The no-delay model estimates only the density-dependent mortality coefficient *α*; all other models estimate *α* together with the delays listed. Within each season the best-supported model has ΔAICc = 0.

| **Model** | **2009-2010** | **2010-2011** | **2011-2012** | **2012-2013** |
|---|---|---|---|---|
| *α* (no delay) | 0.0 | 2.52 | 1.27 | 4.53 |
| *τ*<sub>*λ*</sub> | 2.36 | 18.30 | 3.14 | 6.86 |
| *τ*<sub>*ϑ*</sub> | 2.09 | 4.85 | 0.00 | 7.16 |
| *τ*<sub>*h*</sub> | 0.34 | 0.00 | 3.62 | 0.00 |
| *τ*<sub>*λ*</sub> + *τ*<sub>*ϑ*</sub> | 4.66 | 20.82 | 2.50 | 9.40 |
| *τ*<sub>*ϑ*</sub> + *τ*<sub>*h*</sub> | 2.21 | 2.52 | 2.57 | 2.56 |
| *τ*<sub>*λ*</sub> + *τ*<sub>*h*</sub> | 3.09 | 11.66 | 3.40 | 2.52 |
| *τ*<sub>*λ*</sub> + *τ*<sub>*ϑ*</sub> + *τ*<sub>*h*</sub> | 5.02 | 14.40 | 3.84 | 5.98 |
| *τ*<sub>*λ*</sub> + *τ*<sub>*ϑ*</sub> + *τ*<sub>*h*</sub> + *τ*<sub>*μ*<sub>*A*</sub></sub> | 11.1 | 17.39 | 6.94 | 8.96 |
| *τ*<sub>*μ*<sub>*E*</sub></sub> + *τ*<sub>*μ*<sub>*J*</sub></sub> + *τ*<sub>*μ*<sub>*A*</sub></sub> | 8.3 | 10.08 | 8.69 | 12.20 |
| *τ*<sub>*λ*</sub> + *τ*<sub>*ϑ*</sub> + *τ*<sub>*h*</sub> + *τ*<sub>*μ*<sub>*E*</sub></sub> + *τ*<sub>*μ*<sub>*J*</sub></sub> + *τ*<sub>*μ*<sub>*A*</sub></sub> | 18.5 | 24.26 | 14.09 | 15.18 |

For a candidate model with parameter vector *θ*, drawn from {*τ_λ_, τ_h_, τ_ν_, τ_µE_, τ_µJ_, τ_µA_, α*}, we denote the simulated egg abundance at time *t_k_* by *E*_model_(*t_k_*; *θ*) and the interpolated ovitrap data at time *t_k_* by *E*_obs_(*t_k_*). Then the sum of squared errors over the *n* observation points is

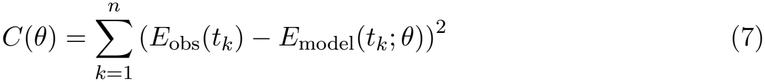

Minimizing this quantity is equivalent to minimizing the squared error in weekly egg abundance. We minimize (7) over the estimated parameters included in each model. However, without constraints, the minimization could return delays longer than the biological processes, or negative values which would be inconsistent with field conditions. We therefore minimize (7) subject to the bounds given in Table 2, which restrict each *τ_i_* to non-negative values and no longer than the maximum lag identified in the correlation analysis of section 3.3.

We implement this process in MATLAB using the function lsqnonlin, which numerically minimizes (7) subject to the bounds in Table 2. Because numerical minimization is sensitive to the initial value, we implement the minimization using the MultiStart routine [57, 58]. This routine repeats the minimization from multiple starting points and helps to improve chances of finding a global rather than a local minimum [59]. We use 100 start points at random within the bounds, and take the parameter set corresponding to the lowest value of (7) as the final estimate.

This yields a fitted parameter set for each candidate model in each season. We then compare the candidate models within each season using AICc, as described below, to identify which delay or combination of delays best explains the observed egg dynamics. Finally, we compare the estimated delays of the selected models across seasons to assess whether the response times are consistent from year to year or vary with the thermal conditions of the season.

### 3.8. Model selection

To determine which combination of temperature-dependent delays best explains the observed egg dynamics, we fit eleven candidate models (Table 4) to the ovitrap data, separately for each of the four seasons from 2009-2010 to 2012-2013.

Model fit was evaluated using the sum of squared errors between observed and simulated egg abundance,

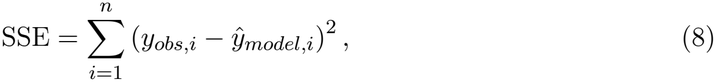

where, *n* is the number of weekly observations. Because each candidate model has a different numbers of parameters, methods that weigh model complexity against model fit, such as Akaike’s Information Criterion (AIC), are more appropriate for model comparison. We used the Akaike Information Criterion (AIC) to compare models while penalizing for the number of estimated parameters *k*:

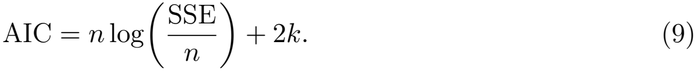

here, *k* is the number of estimated delay parameters, density-dependent mortality (*α*), and the residual variance *σ*^2^ [60]. In our candidate set, *k* ranged from 2 in the no-delay model to 8 in the model including all six delays.

To employ AIC for model comparison, the ratio between the number of data points *n* and the number of estimated parameters *k* must be large enough, that is, *n/k >* 40 [60]. If this ratio is not large enough, the corrected AIC (AICc) provides a suitable alternative metric [61]. In this study, *n/k <* 40 for the no-delay model to the full model, so the criterion was not met for the more complex candidates. We therefore compared AICc across all models to maintain consistency. AICc includes an additional penalty term that increases as the ratio of parameters *k* to sample size *n* increases:

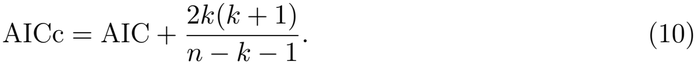

For each season, we ranked candidate models using ΔAICc, calculated as the difference between each model’s AICc and the lowest AICc among all candidate models for that season,

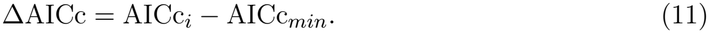

Following Burnham and Anderson, models with Δ*_i_* ≤ 2 are considered well supported by the data, models with 4 ≤ Δ*_i_* ≤ 7 are less supported, and models with Δ*_i_ >* 10 are not supported and are dropped from further consideration.

### 3.9. Basic Offspring Number

Mosquito abundance depends on how conditions accumulate over the season as temperature varies seasonally [46]. We define a threshold for this periodic system, the basic offspring number R_0_, following the framework of Wang and Zhao [62] for compartmental models in periodic environments. In a periodic environment, R_0_ is defined as the spectral radius of the next-generation operator [62, 63], and it can be interpreted as the asymptotic per-generation growth factor of the female population, i.e. the long-run ratio of the sizes of successive generations [64]. The mosquito population dies out if R_0_ *<* 1 and persists if R_0_ *>* 1. The system (1) has a trivial equilibrium *x^∗^* = (*E^∗^, J^∗^, A^∗^*) = (0, 0, 0). We linearize the system (1) at the extinction state *x^∗^* = (0, 0, 0) gives

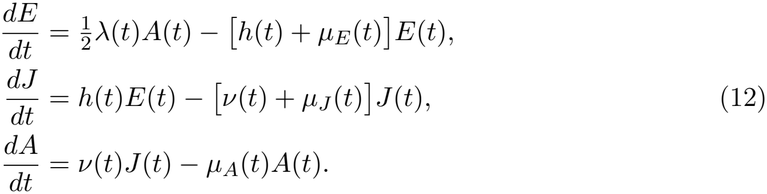

Following [65] and using the notation in Wang and Zhao [62], the next generation matrix *F* (*t*) describes the fecundity, i.e., the production of new offspring, and a matrix *V* (*t*) describes the transitions between life stages together with natural mortality. For system (1), these are

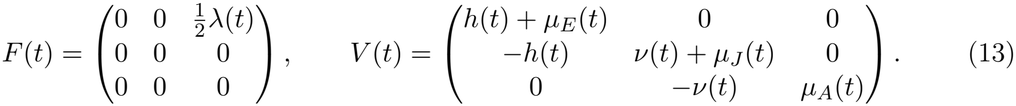

The linearized system (12) can then be written as

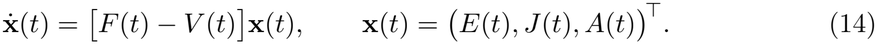

Each temperature-dependent parameter is evaluated at a lagged temperature *T* (*t* − *τ_i_*). Because *T* is periodic with period *T*_per_ = 52 weeks, each lagged parameter is also *T*_per_-periodic, so the linearized system (14) is a *T*_per_-periodic linear system and the framework of [62] applies.

Following [62], we divide the reproduction matrix *F* (*t*) by a trial value *η >* 0 and integrate the resulting system over one period:

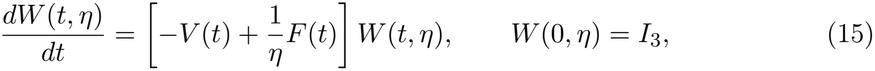

where *W* (*t, η*) is the 3 × 3 fundamental matrix of this scaled system, i.e. its columns are the solutions starting from the unit vectors of the egg, juvenile and adult compartments. Its value after one period, *W* (*T*_per_*, η*), is the monodromy matrix [62], which maps the state at the start of a year to the state one year later.

Let *r*(·) denote the spectral radius (the largest absolute value of the eigenvalues) of a matrix. Since *F* (*t*) is nonnegative and the off-diagonal entries of −*V* (*t*) are nonnegative, *r*(*W* (*T*_per_*, η*)) is continuous and nonincreasing in *η* [62, Theorem 2.1]. The basic offspring number R_0_ is the unique positive value of *η* satisfying

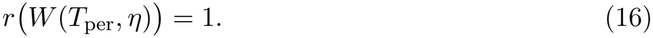

Numerically, for each trial value of *η* we integrated (25) over one period, computed *r*(*W* (*T*_per_*, η*)), and located the root of (16) by bisection [66]; details are given in Supplementary Section 5.5. Setting *η* = 1 in (25) recovers the linearized system (14), whose monodromy matrix is Φ*_F−V_* (*T*_per_) = *W* (*T*_per_, 1). By Theorem 2.2 of [62], R_0_ *>* 1 if and only if *r*(Φ*_F−V_* (*T*_per_)) *>* 1, and R_0_ *<* 1 if and only if *r*(Φ*_F−V_* (*T*_per_)) *<* 1.

## 4. Result

### 4.1. Descriptive results

Weekly ovitrap data showed seasonal variation in egg count across the study period. Seasonal patterns of *Ae. aegypti* oviposition in this dataset have been described previously [16]. Total seasonal egg counts varied, with 101,278 eggs in 2009-2010, 101,956 eggs in 2011-2012, 65,640 eggs in 2011-2012, and 27,218 eggs in 2012-2013. Peak weekly counts ranged from 2,347 eggs (15 January 2013) to 15,983 eggs (20 March 2012) (Figure 4; Supplementary Table 7). Mean November–December temperature was similar across all four years, ranging from 22.4 °C to 23.2 °C.

**Figure 4:**
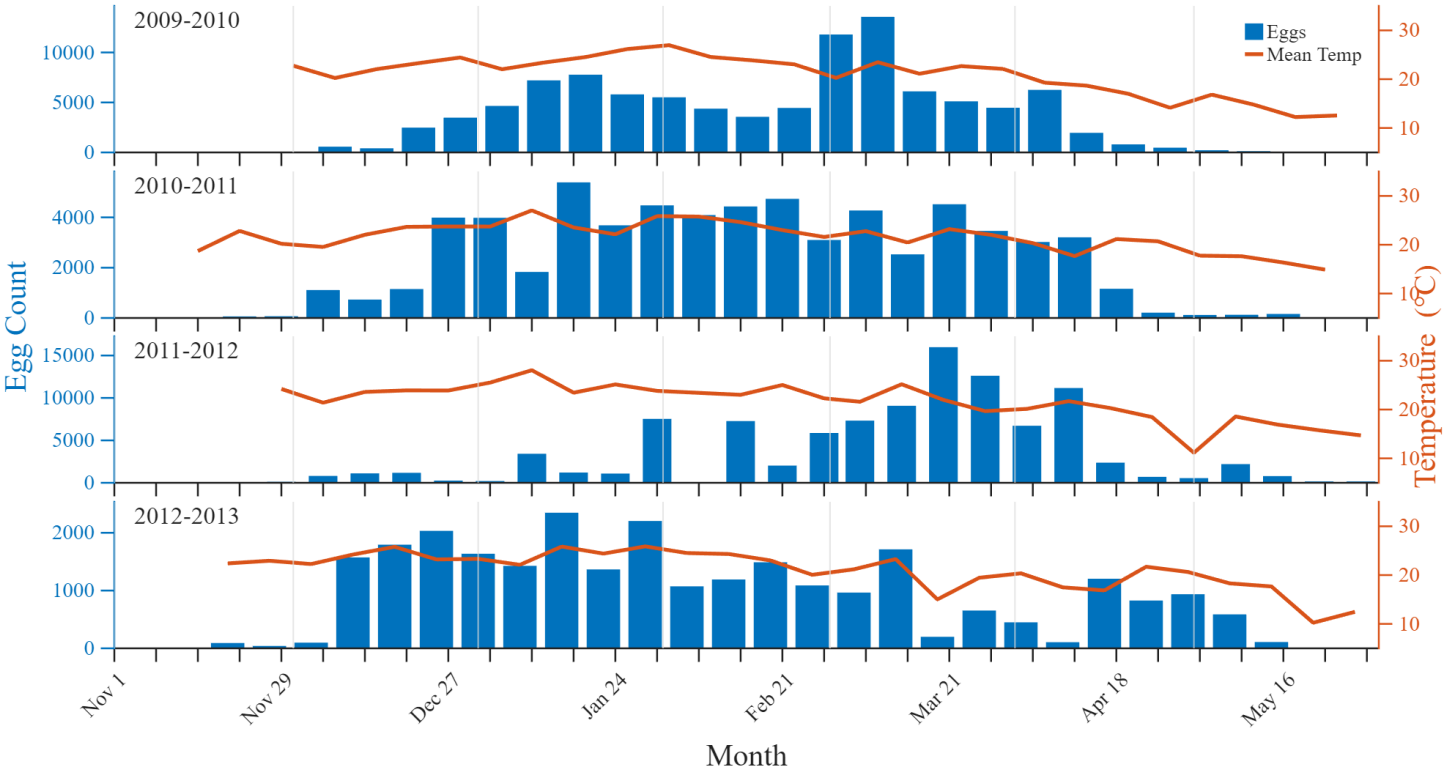
Weekly ovitrap data and mean weekly temperature across four seasons in Córdoba, Argentina (2009–2010, 2010–2011, 2011–2012, and 2012–2013). Blue bars represent observed egg abundance, the solid orange line indicates mean weekly temperature.

### 4.2. Correlation in lags between ovitrap data and mean weekly temperature

To study whether egg abundance responded to temperature with a delay, we calculated Spearman rank correlation coefficients between weekly ovitrap data and temperature at lags of 0 to 10 weeks, separately for each season. Lagged correlations were positive and statistically significant at multiple lags in all four seasons, but the lag at which the correlation was strongest varied between seasons (Figures 5). Mean temperature was positively correlated with egg abundance at short to moderate lags (Table 8). In 2009-2010, the correlation was strongest at a lag of four weeks (*ρ* = 0.67, *p <* 0.05), and correlations for all lags from lag 0 to lag 7 were significant (Figure 5). In 2010-2011, the correlation was strongest at lag two (*ρ* = 0.78, *p <* 0.05), and correlations for all lags from lag 0 to lag 5 were significant. In 2011-2012, the strongest correlation was at lag four (*ρ* = 0.62, *p <* 0.05); correlations for lags 7, 8, and 10 were also significant. In 2012-2013, the correlation was strongest at lag zero (*ρ* = 0.73, *p <* 0.05), and correlations for all lags until lag 6 were significant.

**Figure 5:**
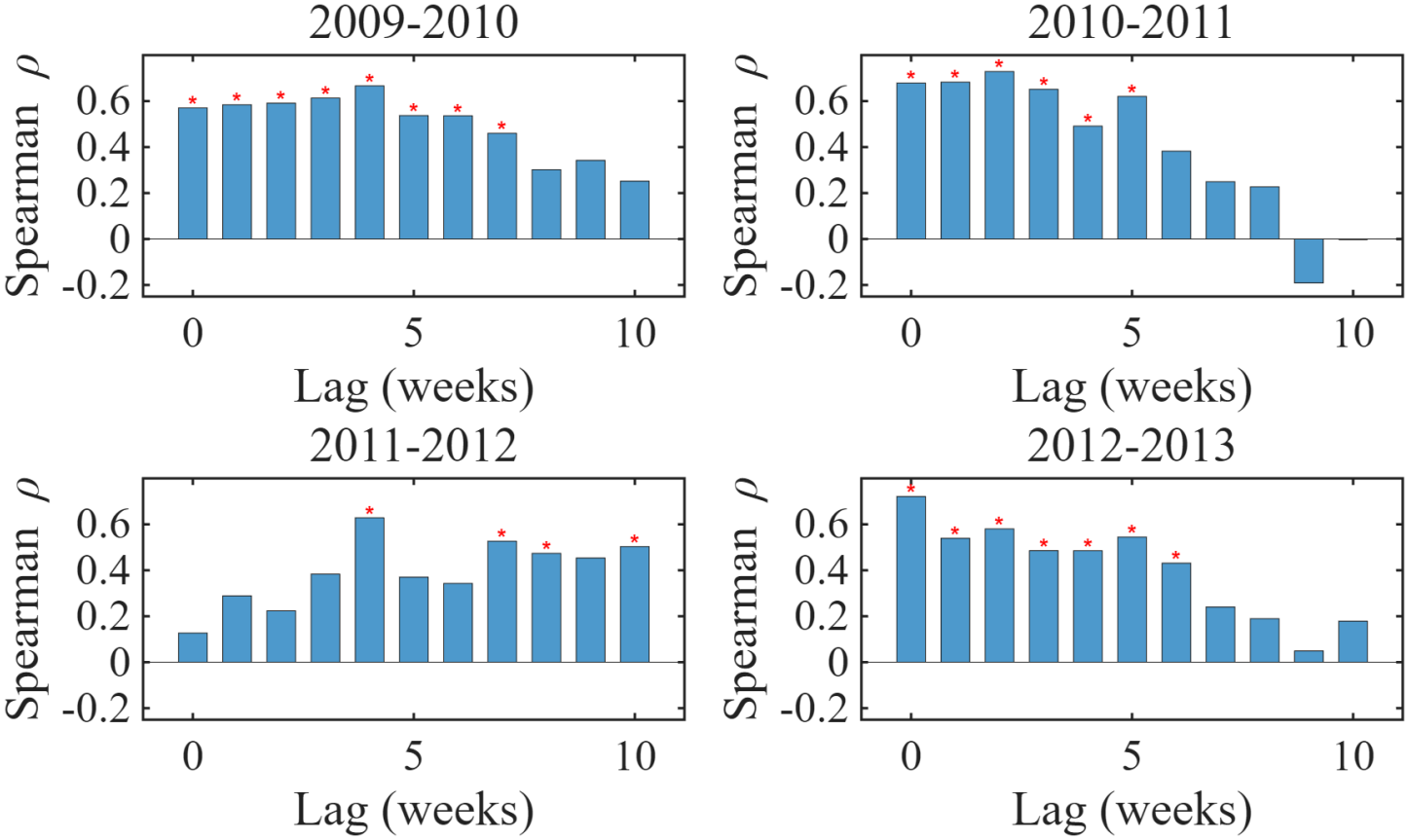
Spearman rank correlation coefficient (*ρ*) between average weekly temperature and ovitrap data across different time lags (0–10 weeks) for four seasonal periods in Córdoba, Argentina (2009–2010, 2010–2011, 2011–2012, and 2012–2013). Bars represent the correlation coefficient at each lag, and red asterisks indicate statistically significant correlations.

### 4.3. Model selection

For each season, we fit eleven candidate models to the weekly ovitrap data, each estimating the density-dependent juvenile mortality coefficient *α* together with a different combination of temperature-dependent delays. The models were then ranked by ΔAICc within each season (Table 4).

The best-fitting combination of delays varied by season (Table 5). In 2009–2010, the no-delay model was the best fit (Figure 6(a)), although the hatching delay model was also well supported (ΔAIC*_c_* = 0.34) with *τ_h_* estimated at 0.87 week (Figure S11a). In 2010–2011 and 2012–2013, a delay in hatching rate alone (*τ_h_*) gave the best fit, though the estimated delay differed between these two seasons; 0.78 weeks in 2010–2011 (Figure 6(b)) and 3.07 weeks in 2012–2013 (Figure 6(d)). Overall, a delay in hatching rate was the best-supported single delay in three of the four seasons, and in the remaining season (2009–2010) it was the only delay model competitive with the no-delay model. In 2011–2012, where a delay in juvenile-to-adult development rate (*τ_ϑ_*) was best supported, *τ_ϑ_* was estimated at 6.27 weeks (Figure 6(c)). The corresponding estimates of the density-dependent juvenile mortality coefficient were *α* = −6.40, −5.72, −6.56, and −4.32 across seasons, with the highest value occurring in 2012–2013, indicating stronger density-dependent regulation in that season.

**Table 5:** Parameter estimates from the best-supported model in each season. Delays are reported in weeks; *τ_h_* denotes a delay in egg hatching and *τ_ϑ_* a delay in juvenile-to-adult development. *α* is the density-dependent juvenile mortality coefficient.

| Season | Best-supported model | Delay estimate | *α* |
|---|---|---|---|
| 2009–2010 | No delay | — | 10<sup>−6.40</sup> |
| 2010–2011 | Hatching delay | *τ<sub>h</sub>* = 0.78 | 10<sup>−5.72</sup> |
| 2011–2012 | Juvenile-to-adult delay | *τ<sub>ϑ</sub>* = 6.27 | 10<sup>−6.56</sup> |
| 2012–2013 | Hatching delay | *τ<sub>h</sub>* = 3.07 | 10<sup>−4.32</sup> |

**Figure 6:**
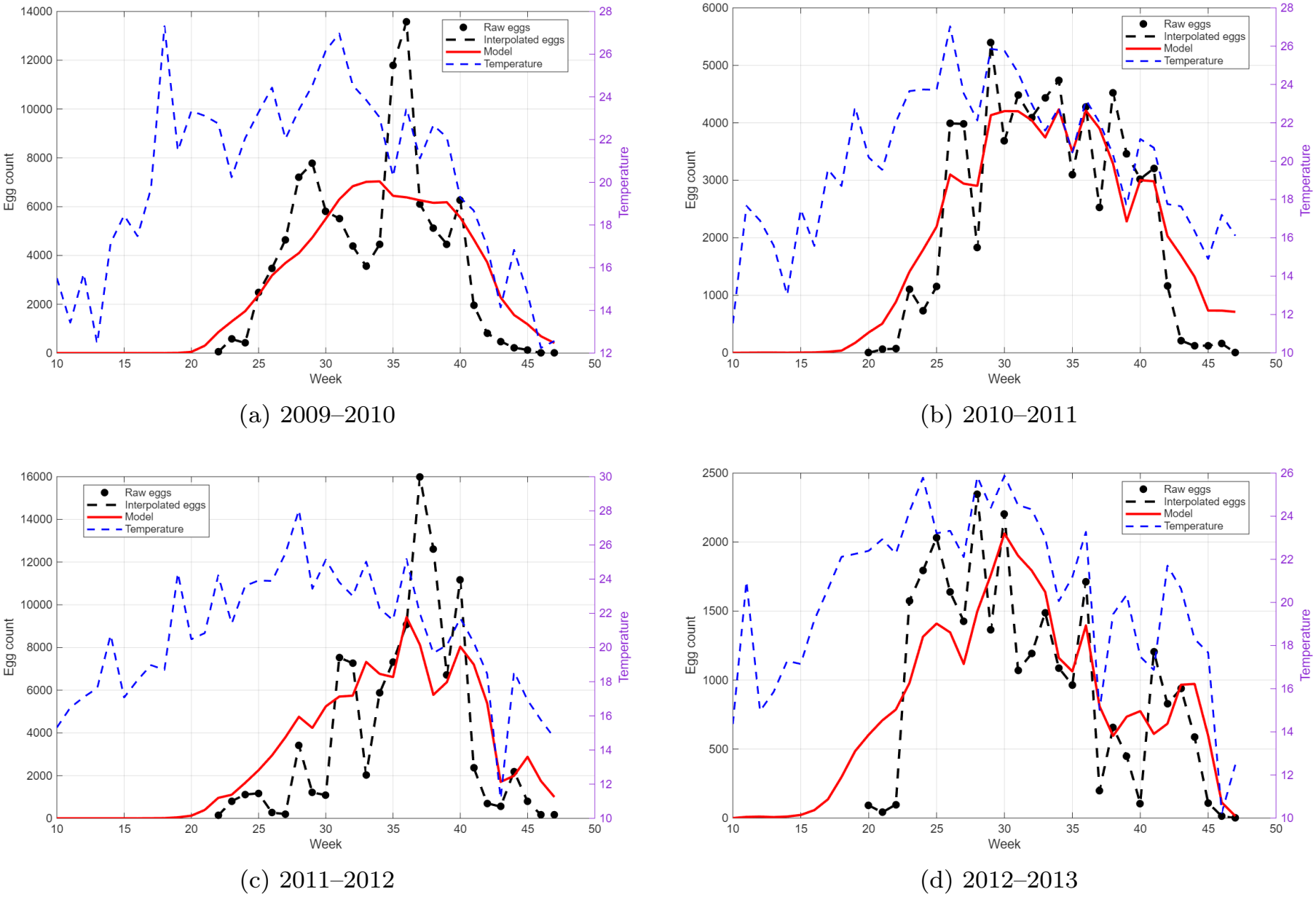
Model predictions fitted to observed abundance data s from 2009 to 2013. (a) baseline model without delays (*τ* = 0) for 2009–2010; (b) best-fit model with a delay in development rate (*τ_ν_*) for 2010–2011; (c) best-fit model with a delay in hatching rate (*τ_h_*) for 2011–2012; and (d) best-fit model with a delay in hatching rate (*τ_h_*) for 2012–2013.

Improvement in fit of the best-supported model relative to the no-delay model was marginal and varied across seasons. For instance, in 2011–2012, the no-delay model and the best-fit model differed by only 1.27 AIC*_c_* units and were equally well supported. In every season, the best-supported model contained at most one delay, and no model with more than one delay fell within ΔAIC*_c_* ≤ 2 of the best model in any season. Models combining three or more delays ranked lower than the best-supported model in every season. Furthermore, the model containing only the mortality delays performed consistently poorly (ΔAIC*_c_*= 8.30–12.20), and the full model with all six delays ranked last in all four seasons (ΔAIC*_c_* = 14.09–24.26). The additional complexity introduced by multiple delays was therefore not supported by the data.

### 4.4. Basic offspring number

We computed the periodic basic offspring number R_0_ for each season by solving (16) numerically, using the temperature-dependent parameters with the estimated delays from the best fit model reported in Table 4. Since the best-supported model varied between seasons, each R_0_ was computed using the delay structure selected for that season. Across all four seasons, R_0_ exceeded unity, indicating environmental conditions consistently supported population persistence throughout the study period. R_0_ ranged from 10.48 to 12.96 across the four seasons, with the lowest values in 2010–2011 and 2011–2012 and the highest in 2012–2013.

**Table 6:** Periodic basic offspring number by season.

| Season | $\mathcal{R}_0$ |
|---|---|
| 2009-2010 | 12.16 |
| 2010-2011 | 10.64 |
| 2011-2012 | 10.48 |
| 2012-2013 | 12.96 |

## 5. Discussion

This study shows how seasonal temperature influences the physiology of *Ae. aegypti* in Córdoba, Argentina, by incorporating fixed time delays into fecundity, development and survival rates [9, 16]. Our analysis shows that mosquito response to temperature are not instantaneous but delayed with seasonal variability. Importantly, the estimated delays are consistent with the lag correlation analysis observed between average temperature and ovitrap data [34]. Though the correlation analysis did not consider each biological process separately, the model estimated delays are within the time period suggested by the correlation. We also estimated the density-dependent parameter *α*, which is a measure representing crowding effects in the larval stage. This term limits larval survival at high density and helps determine population size [26].

The periodic basic offspring number (R_0_) exceeded unity in each of the four simulated seasons, indicating that the mosquito population establishes and persists under local seasonal temperature variations. Desiccation-resistant eggs and warm urban refuges likely contribute to this overwinter survival [35], supporting the sustained establishment of *Ae. aegypti* in Córdoba following its reintroduction. Furthermore, the values of R_0_ across seasons corresponds to the documented epidemiological record for the city. Autochthonous dengue transmission was first recorded in 2009 [50], followed by an inter-epidemic period before resuming in 2012–2013 [16]. The two highest R_0_ estimates occurred during active transmission years (12.16 in 2009–2010 and 12.96 in 2012–2013), while lower values (10.64 and 10.48) fall within the low-activity years (2010–2011 and 2011–2012). Because R_0_ is derived from temperature-driven vector traits, this alignment provides independent support for the model.

Our estimated delays show interannual variability. The lag between temperature and its effect on population dynamics differed in magnitude across seasons, being shorter in some years and extending several weeks longer in others. The fitted delays ranged from approximately 0–6 weeks, which is consistent with the short response times reported for *Ae. aegypti* to temperature [25]. Egg development at 28°C takes roughly 2.5 days, with embryonic times of 3.8–4.4 days and hatching success of 58–84% reported across Brazilian populations [11]. The full egg-to-adult cycle takes 7 days at 30°C to 14–20 days at 20°C [7, 14]. In Córdoba, juvenile development of the local population stops below 11.11°C and requires 93.74 degree-days to complete; total immature development decreases from 21.9 days at 15.2°C to 8.6 days at 25.3°C, with immature survival of 26–92% [9]. The Córdoba subpopulation also differs from other Argentine subpopulations in development time and reproductive output under the same rearing conditions [45], and field studies show that embryonated eggs survive the local winter, with 68.8% hatching at the first flooding after winter [55]. Field studies from Buenos Aires show that immature-stage survival extends from early spring through early winter, with mortality caused mainly by cold fronts rather than by low temperature alone [35]. These short-term thermal events affect reproductive timing and may explain the interannual variability estimated by our model. Cross-population comparisons from Colombia, Peru, Brazil, Saudi Arabia, and central India further show that the biological processes vary even under similar rearing temperatures [56, 67–70].

The best-supported delay structure varied across the four seasons. In 2010-2011 and 2012-2013, the hatching delay model fitted best, suggesting that standing water availability and other triggers of hatching may limit population growth [16, 71]. In 2011-2012, the developmental delay model fitted best, indicating that the effect of temperature on larval and pupal maturation time may have driven the dynamics. In 2009–2010, the no-delay model had the lowest AICc of all candidate models, although the hatching delay model was equally well supported (ΔAICc = 0.34). This interannual variability reflects basic ectotherm physiology, where warmer periods are generally associated with shorter delays and faster response times, while cooler conditions lead to longer delays and slower responses [7, 14, 72, 73]. Consequently, time lags between temperature and biological responses are not fixed, but shift according to seasonal thermal conditions. Aggregating data across multiple years overlooks these year-specific timing differences; analyzing seasons independently is therefore necessary to account for the thermal heterogeneity driving vector dynamics.

Our model has several limitations. First, although temperature provides the primary seasonal signal for oviposition activity, it does not fully explain the observed variability. Other environmental factors such as precipitation and humidity can also affect mosquito timing. For example, dry periods can delay egg hatching, while humidity influences egg survival and adult activity [71]. Humidity is moreover not independent of temperature [74], and semi-field experiments show that high relative humidity reduces larval survival and adult emergence in *Ae. albopictus* at temperatures near or above its thermal optimum [75]. Because our temperature-dependent functions are fitted without reference to humidity, they implicitly consider any such interaction present in the underlying data. Second, mosquito population is highly sensitive to other environmental and demographic heterogeneity. *Ae. aegypti* breeding environments are highly heterogeneous within urban areas, with container type, material, and surrounding micro habitat [76]. Outdoor larval habitats also experience higher fluctuation in temperature and relative humidity than sheltered or indoor habitats [75]. Consequently, the temperature experienced by sheltered habitat may differ from ambient temperature used in the model. This cohort overlap, carryover of eggs from earlier seasons, and environmental heterogeneity can shorten or increase the time delay between temperature and observed egg abundance. Third, we simplify our model by considering fixed-delays. Future work could explore distributed delays to more explicitly capture the effects of temperature on biological processes and life stage duration [77]. Accumulated temperatures also influence mosquito physiological response. Although temperature accumulation or degree-day effects are not included in this model, incorporating them could improve model performance in seasonal environments like Córdoba [9]. Additionally, while average temperature is used to represent thermal fluctuation, minimum and maximum temperatures can also influence the timing of mosquito developmental responses [39]. Very low nighttime temperatures can slow development and survival, while high daytime temperatures can accelerate development or increase mortality. These fluctuations can alter the effective delay between temperature changes and mosquito biological responses. Considering temperature extremes alongside average temperature may therefore provide a more realistic representation of the environmental conditions.

Despite these limitations, our study shows that mosquito responses to temperature in warm temperate regions are short and temperature-dependent and vary between seasons. Explicitly incorporating temperature improves our understanding of vector abundance and disease risk under changing climate conditions.

## Data Availability

All data produced in the present study are available upon reasonable request to the authors

## Supplementary Material

### 5.1. Descriptive result

**Table 7:** Summary of weekly ovitrap collections by season. Percentages give the proportion of the seasonal total deposited on or before 31 December.

|  | **2009–2010** | **2010–2011** | **2011–2012** | **2012–2013** |
|---|---|---|---|---|
| Weeks sampled | 26 | 28 | 26 | 28 |
| First egg record | 1 Dec | 22 Nov | 29 Nov | 20 Nov |
| Last egg record | 11 May | 16 May | 29 May | 21 May |
| Total eggs | 101,278 | 65,640 | 101,956 | 27,218 |
| Peak weekly count | 13,570 | 5,393 | 15,983 | 2,347 |
| Date of peak | 9 Mar | 17 Jan | 20 Mar | 15 Jan |
| Eggs before 31 Dec (%) | 6.9 | 10.8 | 3.4 | 20.7 |
| Date of 50% accumulation | 2 Mar | 14 Feb | 20 Mar | 29 Jan |

### 5.2. Interpolated temperature and ovitrap data

**Figure S7:**
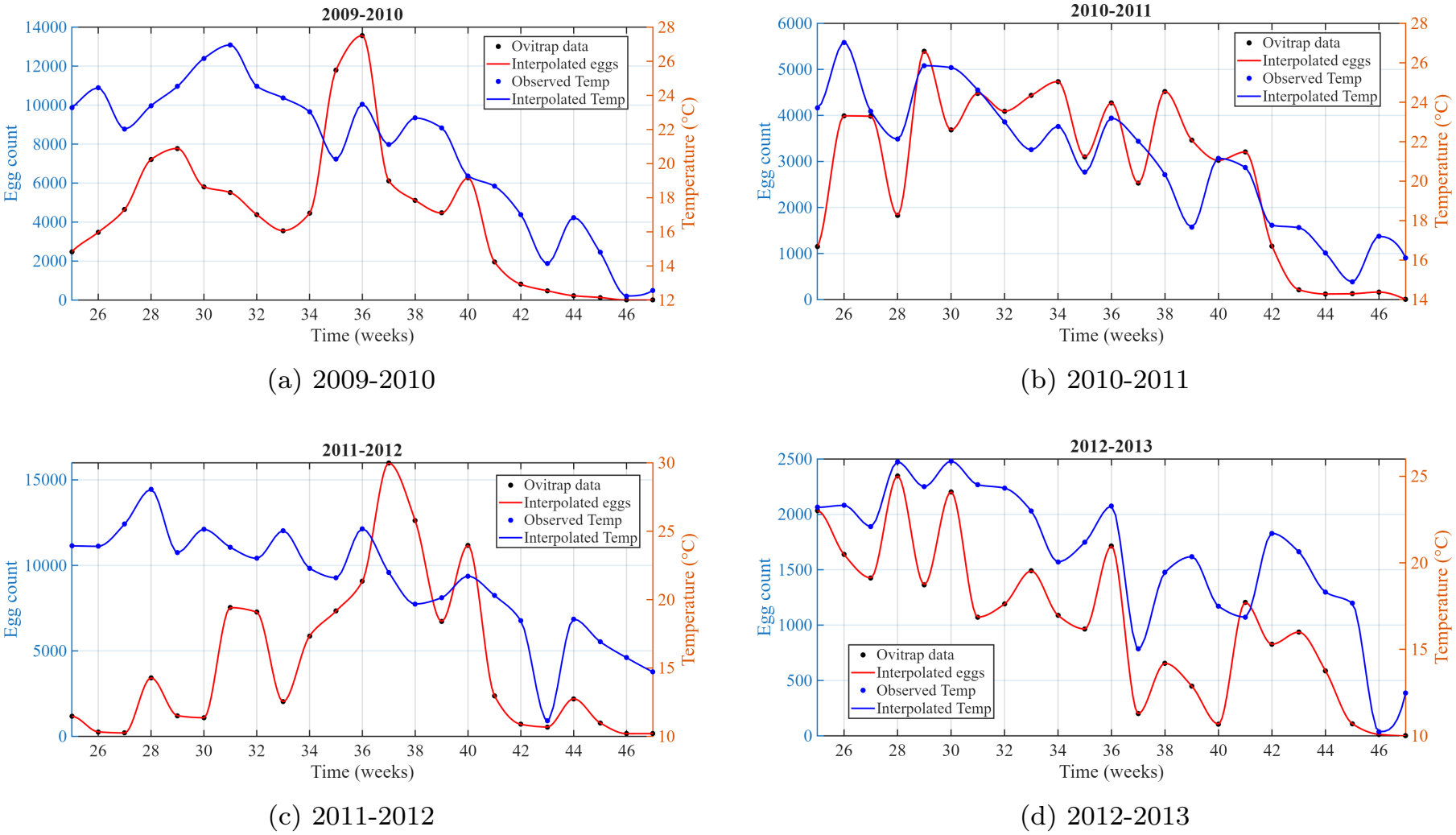
Interpolated average temperature and ovitrap data for (a) 2009–2010, (b) 2010–2011, (C) 2011–2012, and (d) 2012–2013. Red points represent observed egg abundance from ovitrap data, red solid line represents interpolated ovitrap data. The blue points show observed average temperature and the blue line shows corresponding interpolated temperature. The dashed black line indicates the observed weekly temperature.

### 5.3. Correlation in lags between ovitrap data and maximum and minimum weekly temperature

**Figure S8:**
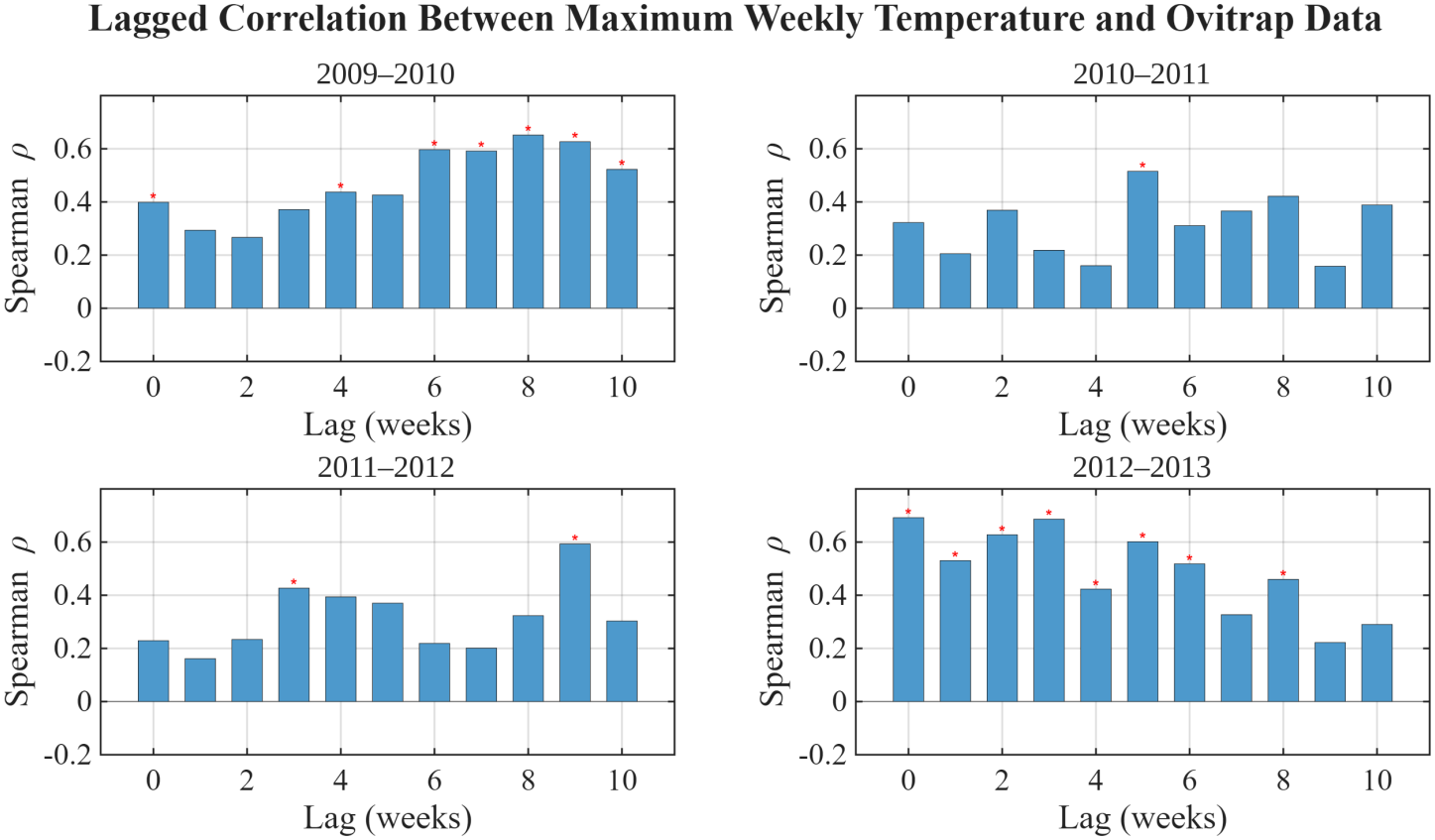
Spearman rank correlation (*ρ*) between maximum weekly temperature and ovitrap data across different time lags (0–10 weeks) for four seasons in Córdoba, Argentina (2009–2010, 2010–2011, 2011–2012, and 2012–2013). Bars represent the correlation coefficient at each lag, and red asterisks indicate statistically significant correlations.

**Figure S9:**
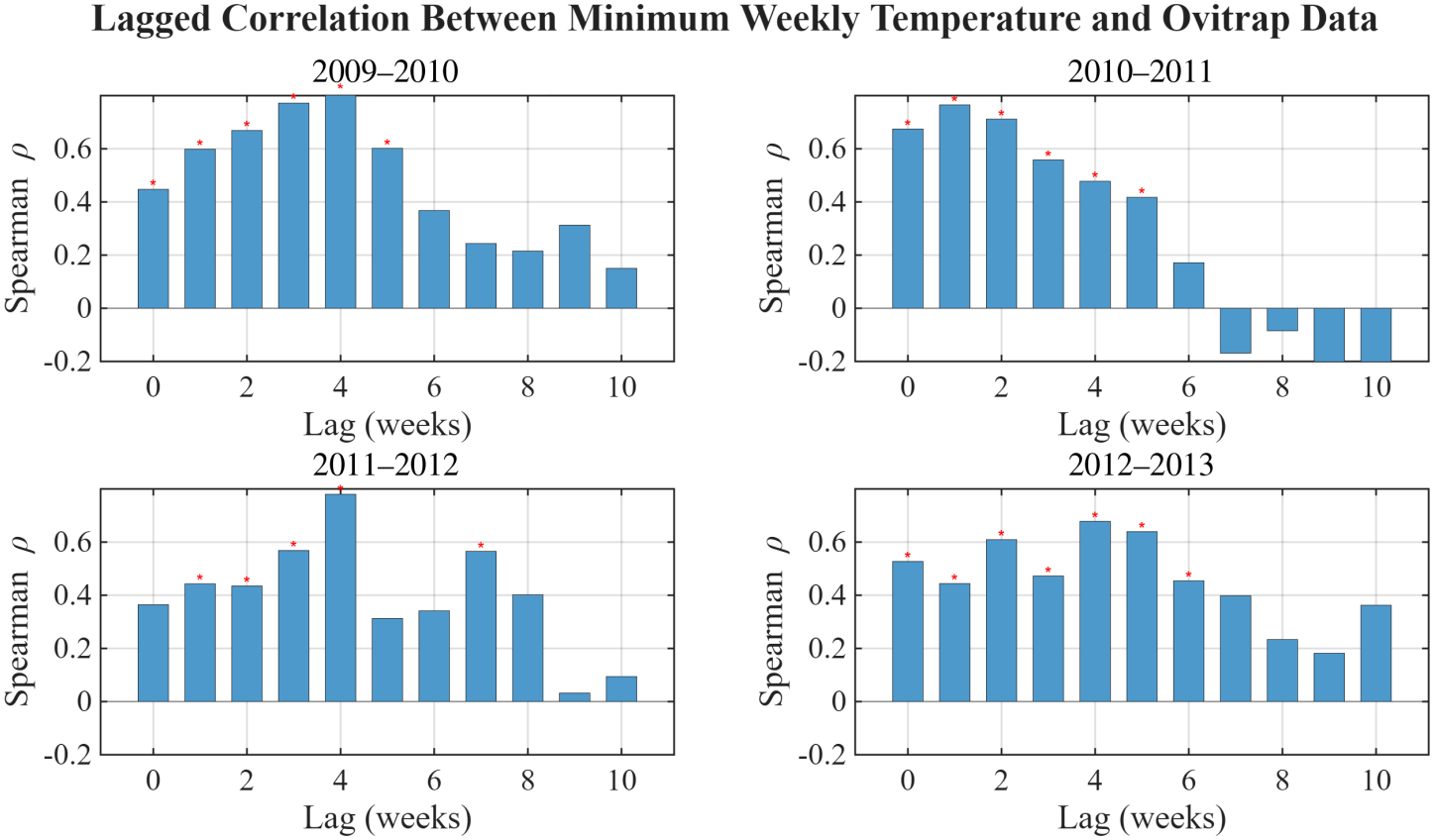
Spearman rank correlation (*ρ*) between minimum weekly temperature and ovitrap data across different time lags (0–10 weeks) for four seasons in Córdoba, Argentina (2009–2010, 2010–2011, 2011–2012, and 2012–2013). Bars represent the correlation coefficient at each lag, and red asterisks indicate statistically significant correlations.

**Table 8:** Spearman correlation (*ρ*) between temperature and egg abundance across lag weeks. P-values are shown in parentheses.

| (a) Lag weeks 0–5. |  |  |  |  |  |  |
| Year | 0 | 1 | 2 | 3 | 4 | 5 |
|---|---|---|---|---|---|---|
| 2009–2010 | 0.570*** (0.0023) | 0.584*** (0.0022) | 0.591*** (0.0024) | 0.613*** (0.0019) | 0.666*** (0.0007) | 0.537** (0.0120) |
| 2010–2011 | 0.679*** (0.00007) | 0.683*** (0.00013) | 0.729*** (0.00004) | 0.652*** (0.00057) | 0.491** (0.0158) | 0.621*** (0.0020) |
| 2011–2012 | 0.127 (0.5354) | 0.288 (0.1617) | 0.223 (0.2924) | 0.383* (0.0718) | 0.628*** (0.0022) | 0.370* (0.0993) |
| 2012–2013 | 0.721*** (0.00003) | 0.539*** (0.0042) | 0.580*** (0.0023) | 0.485** (0.0149) | 0.485** (0.0173) | 0.544*** (0.0081) |
| (b) Lag weeks 6–10. |  |  |  |  |  |  |
| Year | 6 | 7 | 8 | 9 | 10 |  |
| 2009–2010 | 0.536** (0.0148) | 0.460** (0.0476) | 0.301 (0.2240) | 0.342 (0.1789) | 0.252 (0.3471) |  |
| 2010–2011 | 0.382* (0.0800) | 0.249 (0.2744) | 0.227 (0.3341) | -0.191 (0.4312) | -0.003 (0.9934) |  |
| 2011–2012 | 0.343 (0.1392) | 0.526** (0.0222) | 0.474** (0.0489) | 0.453* (0.0693) | 0.503** (0.0493) |  |
| 2012–2013 | 0.431** (0.0466) | 0.240 (0.2928) | 0.189 (0.4220) | 0.049 (0.8428) | 0.179 (0.4769) |  |

Significance levels: \* *p* < 0.10, \*\* *p* < 0.05, \*\*\* *p* < 0.01.

**Figure S10:**
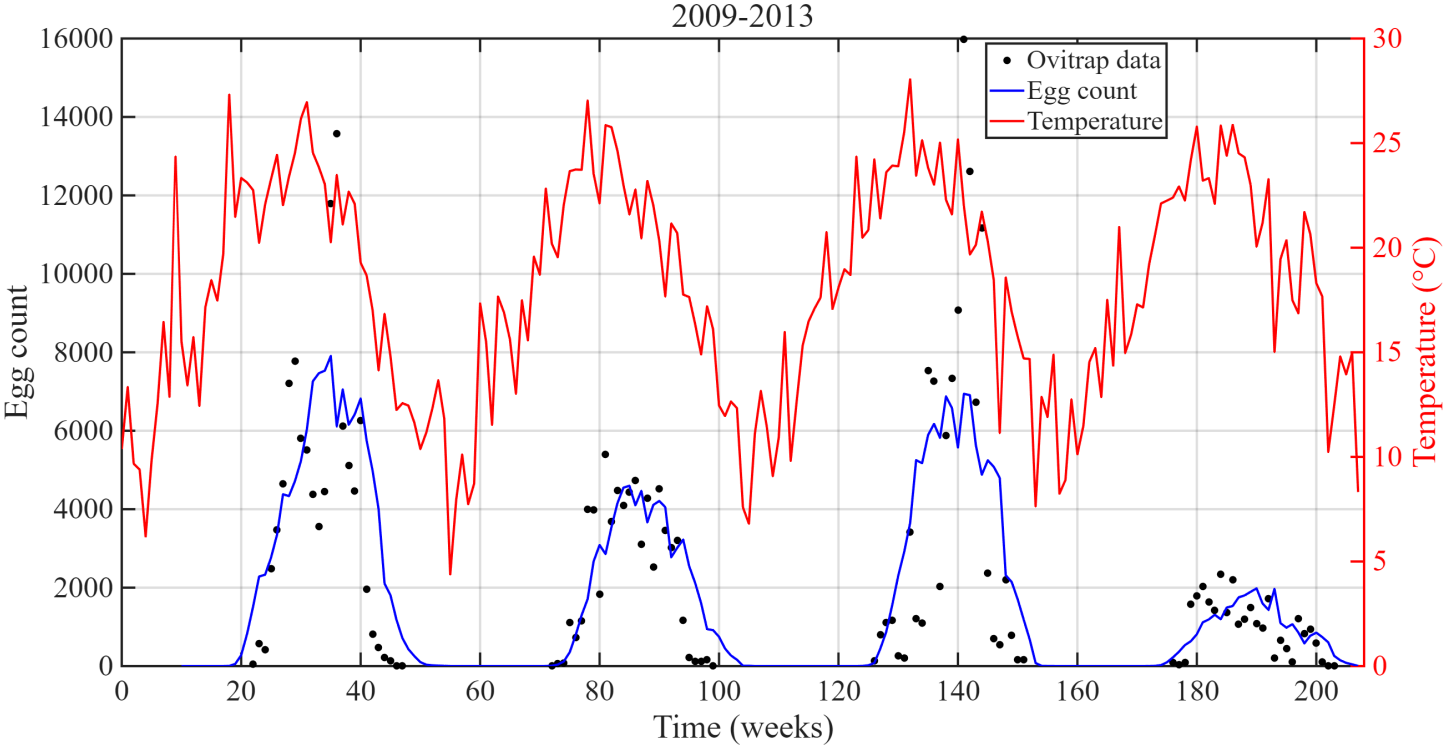
Simulated model fit for four aggregated seasons with each season having individual *α* with estimated delays for each temperature-dependent parameters.

### 5.4. Best fit model

**Figure S11:**
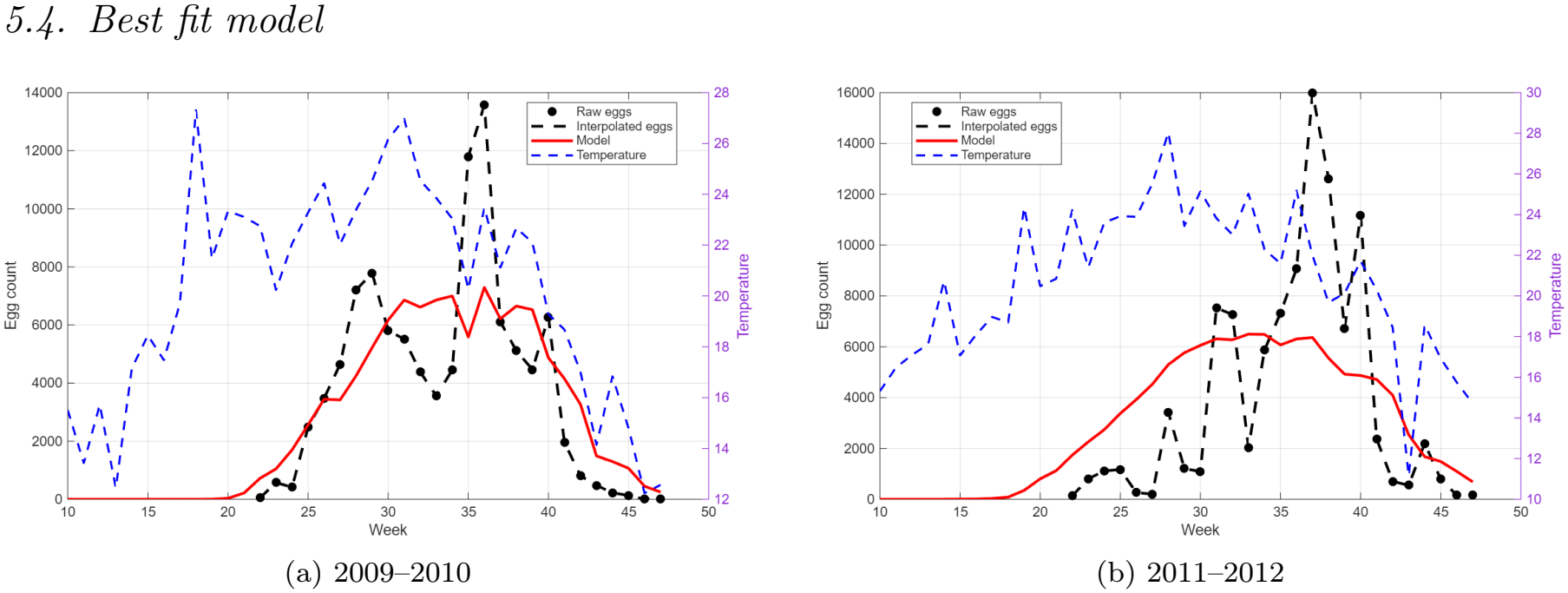
For 2009–2010 the hatching-delay model was equally supported by the data (ΔAIC*_c_* = 0.34), with *τ_h_* = 0.87 weeks. For 2011–2012 the no-delay model was equally supported by the data (ΔAIC*_c_*= 1.23), with *α* = 10*^−^*^6.23^.

### 5.5. Computation of the basic offspring number

The full model is

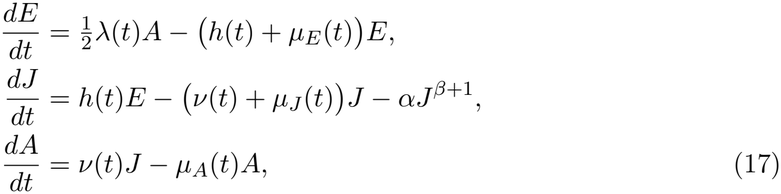

where *αJ^β^*^+1^ represents density-dependent juvenile mortality and *x^∗^* = (0, 0, 0) is an equilibrium for all *t*.

Write *x* = (*E, J, A*)*^⊤^* and decompose (17) as *dx_i_/dt* = F*_i_*(*t, x*) − V*_i_*(*t, x*) with V*_i_* = V*_i_*^−^ − V*_i_*^+^, where F*_i_* is the rate of production of new individuals entering compartment *i*, V*_i_*^+^ the rate of transfer into compartment *i* from other compartments, and V*_i_^−^* the rate of transfer out of compartment *i*. For (17),

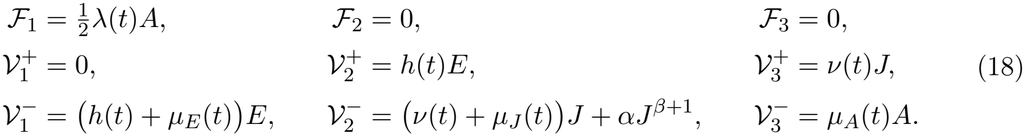

Only oviposition produces individuals that were not already present, so *F* has a single entry 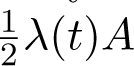; hatching and maturation are transfers between existing compartments and belong to *V*.

Linearising (17) about *x^∗^* gives *A*(*t*) = *F* (*t*) − *V* (*t*) with *F* (*t*) = *∂*F*/∂x*|*_x∗_* and *V* (*t*) = *∂*V*/∂x*|*_x∗_*, that is

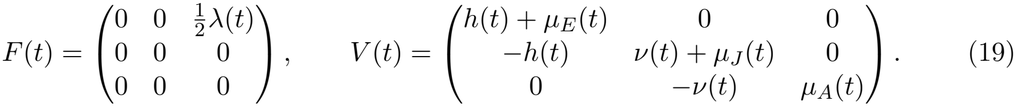

The density-dependent term does not appear in *V* (*t*): its derivative is *∂*(*αJ^β^*^+1^)*/∂J* = *α*(*β* + 1)*J^β^*, which vanishes at *J* = 0 for *β >* 0. Both *F* and *V* are *ω*-periodic with *ω* = 52 weeks.

Let *Y* (*t, s*), *t* ≥ *s*, be the evolution operator of the linear *ω*-periodic system *dy/dt* = −*V* (*t*)*y*; that is, the 3 × 3 matrix satisfying

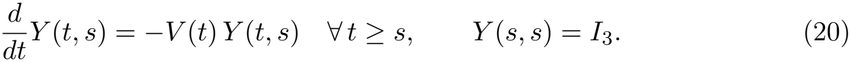

Let *Y_ij_*(*t, s*) denote the (*i, j*) entry of *Y* (*t, s*), where *i, j* ∈ {*E, J, A*} index the egg, juvenile and adult stages. Because *V* (*t*) contains only the stage-transition rates (*h*, *ν*) and the mortality rates (*µ_E_*, *µ_J_*, *µ_A_*), and not fecundity, *Y_ij_*(*t, s*) is the probability that an individual in stage *j* at time *s* is alive and in stage *i* at time *t*. Thus *Y* follows an individual forward in time through maturation and death only.

Let *ϕ*(*s*) be the *ω*-periodic distribution of newly laid eggs, so that *F* (*s*)*ϕ*(*s*) is the rate at which new individuals are introduced at time *s*. Of those introduced at time *s*, the survivors at time *t* are given by *Y* (*t, s*)*F* (*s*)*ϕ*(*s*). Integrating over all earlier times *s* therefore gives the total population alive at time *t*,

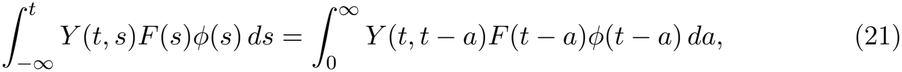

where *a* = *t* − *s* is the age of the individual.

Let *C_ω_* be the ordered Banach space of *ω*-periodic continuous functions from *R* to *R*^3^ with the maximum norm. The next-generation operator *L* : *C_ω_* → *C_ω_* is

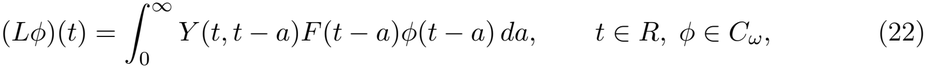

and following Wang and Zhao [62] the basic offspring number is its spectral radius,

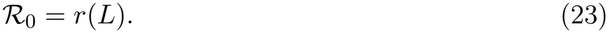

### Verification of conditions (A1)-(A7) in Wang and Zhao [62]

Unlike the epidemiological models to which Wang and Zhao [62] is usually applied, every compartment here belongs to the population whose growth is being considered. Consequently *n* = *m* = 3: there are no uninfected compartments, and the analogue of the disease-free subspace is the extinction state *X_s_* = {*x* ≥ 0 : *E* = *J* = *A* = 0} = {*x^∗^*} with *x^∗^* = (0, 0, 0). Two of the seven conditions constrain quantities that do not arise in this setting and are therefore automatically satisfied, as noted below.

*(A1).* From (18), each of F*_i_*, *V*^+^_*i*_ and *V*^−^_*i*_ is a product of a nonnegative rate and a nonnegative state variable, hence nonnegative on *R* × *R*^3^_+_. The rates *λ, h, ν, µ_E_, µ_J_, µ_A_* are continuous functions of temperature (Section 3.5), and *T* (*t*) is continuous, so each term is continuous in *t*. All terms are linear in *x* except *αJ^β^*^+1^, which is continuously differentiable on *J* ≥ 0 for *β >* 0.

*(A2). T* (*t*) is *ω*-periodic by construction with *ω* = 52 weeks, and each rate is a fixed function of a lagged temperature *T* (*t* − *D*), which is again *ω*-periodic. Hence F*_i_*, *V*^±^_*i*_, and therefore *F* (*t*) and *V* (*t*), are *ω*-periodic.

*(A3)*. Each *V*^−^_*i*_ in (18) carries *x_i_* as a factor: 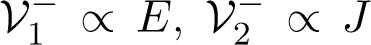 (including the density-dependent term, since *β* + 1 *>* 0), and 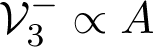. Thus *x_i_*= 0 implies *V*^−^_*i*_ = 0.

*(A4).* The condition requires F*_i_*= 0 for *i > m*, ensuring that new individuals are not produced directly into the uninfected compartments. Here *m* = *n* = 3, so the index set is empty. The requirement is met regardless: *F* has the single nonzero entry 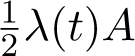, so new individuals enter only through the egg stage.

*(A5).* At *x* = *x^∗^* we have *A* = *J* = *E* = 0, so 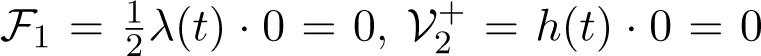, and 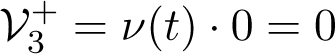, with 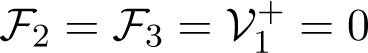 identically.

*(A6)*

In the epidemiological setting of Wang and Zhao, (A6) requires *r*(Φ*_M_* (*ω*)) *<* 1, where *M* (*t*) = [∂*f_i_*(*t*, *x^∗^*)/∂*x_j_*]_*i,j>m*_ is the Jacobian of the subsystem governing the uninfected compartments and Φ*_M_* (*ω*) its monodromy matrix. Here *m* = *n* = 3, so the index set is empty, *M* (*t*) is the 0 × 0 matrix, and the inequality holds with no restriction on the model.

*(A7).* Setting *F* ≡ 0 leaves *dx/dt* = −*V* (*t*)*x*. The matrix −*V* (*t*) is lower triangular with diagonal entries −(*h* + *µ_E_*), −(*ν* + *µ_J_*) and −*µ_A_*, so the Floquet multipliers of Φ*_−V_*(*ω*) are 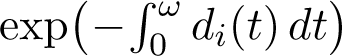, where *d*_1_ = *h* + *µ_E_*, *d*_2_ = *ν* + *µ_J_* and *d*_3_ = *µ_A_* are the diagonal entries of *V* (*t*). Hence

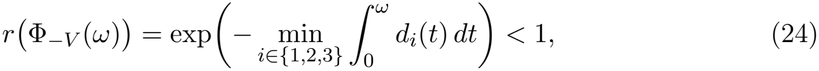

since *µ_E_*(*t*)*, µ_J_* (*t*)*, µ_A_*(*t*) *>* 0 for every *t* (Equation (4)) and each *d_i_* is therefore strictly positive, making every integral in (24) positive. Without reproduction the population declines to extinction.

We note that the off-diagonal entries of −*V* (*t*), namely *h*(*t*) ≥ 0 and *ν*(*t*) ≥ 0, are non-negative, so −*V* (*t*) is cooperative. Combining with *F* (*t*) ≥ 0 it yields the monotonicity of *r*(*W* (*ω, η*)) in *η* used below.

### Computation of R_0_

Since *L* acts on an infinite-dimensional function space, *r*(*L*) cannot be evaluated directly. [62] provide a finite-dimensional characterization. For *η >* 0, let *W* (*t, η*) := *W* (*t,* 0*, η*) be the matrix solution of

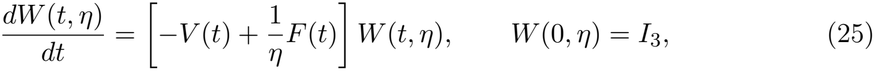

so that *W* (*ω, η*) is the monodromy matrix of the system in which reproduction has been scaled by 1*/η*. Theorem 2.1 of Wang and Zhao [62] is:

(i) if *r*(*W* (*ω, η*)) = 1 has a positive solution *η*_0_, then *η*_0_ is an eigenvalue of *L* and R_0_ *>* 0;
(ii) if R_0_ *>* 0, then *η* = R_0_ is the unique solution of *r*(*W* (*ω, η*)) = 1;
(iii) R_0_ = 0 if and only if *r*(*W* (*ω, η*)) *<* 1 for all *η >* 0.

Since *λ*(*t*) *>* 0 on a subset of [0*, ω*] of positive measure, *F* (*t*) ≢ 0 and reproduction occurs, so R_0_ *>* 0 by part (i); case (iii) is excluded. Part (ii) then applies: R_0_ is the unique root of *r*(*W* (*ω, η*)) = 1. By Theorem 2.2 of Wang and Zhao [62], R_0_ − 1 has the same sign as *r*(Φ_F−V_(*ω*)) − 1. The extinction state is therefore locally asymptotically stable when R_0_ *<* 1 and unstable when R_0_ *>* 1, so that a small introduced population dies out in the first case and grows in the second.

## References

[1] Scott C. Weaver and William K. Reisen. Present and future arboviral threats. Antiviral Research, 85:328–345, 2010.

[2] D. J. Gubler. Resurgent vector-borne diseases as a global health problem. Emerging Infectious Diseases, 4:442–450, 1998.

[3] D. J. Gubler. Epidemic dengue/dengue hemorrhagic fever as a public health, social and economic problem in the 21st century. Trends in Microbiology, 10:100–103, 2002.

[4] Samir Bhatt, Peter W. Gething, Oliver J. Brady, Jane P. Messina, Andrew W. Farlow, Catherine L. Moyes, John M. Drake, John S. Brownstein, Anne G. Hoen, Osman Sankoh, Monica F. Myers, Dylan B. George, Thomas Jaenisch, G. R. William Wint, Cameron P. Simmons, Thomas W. Scott, Jeremy J. Farrar, and Simon I. Hay. The global distribution and burden of dengue. Nature, 496(7446):504–507, 2013.

[5] Moritz U. G. Kraemer, Marianne E. Sinka, Kirsten A. Duda, et al. The global distribution of the arbovirus vectors *Aedes aegypti* and *Ae. albopictus*. eLife, 4:e08347, 2015. doi:10.7554/eLife.08347.

[6] Erin A. Mordecai, Jeremy M. Cohen, Michelle V. Evans, Prithvi Gudapati, Leah R. Johnson, Catherine A. Lippi, Kerri Miazgowicz, Courtney C. Murdock, Jason R. Rohr, Sadie J. Ryan, Van Savage, Marta S. Shocket, Anna Stewart Ibarra, Matthew B. Thomas, and Daniel P. Weikel. Detecting the impact of temperature on transmission of Zika, dengue, and chikungunya using mechanistic models. PLoS Neglected Tropical Diseases, 11(4):e0005568, 2017.

[7] L. M. Rueda, K. J. Patel, R. C. Axtell, and R. E. Stinner. Temperature-dependent development and survival rates of *Culex quinquefasciatus* and *Aedes aegypti* (diptera: Culicidae). Journal of Medical Entomology, 27(5):892–898, 1990.

[8] S. R. Christophers. Aedes aegypti, the yellow fever mosquito: its life history, bionomics and structure. Cambridge University Press, London, 1960.

[9] Marta G. Grech, Paolo D. Sartor, Walter R. Almirón, and Francisco F. Ludeña-Almeida. Effect of temperature on life history traits during immature development of *Aedes aegypti* and *Culex quinquefasciatus* (Diptera: Culicidae) from Córdoba city, Argentina. Acta Tropica, 146:1–6, 2015. doi:10.1016/j.actatropica.2015.02.010.

[10] A. N. Clements. The Biology of Mosquitoes, Vol. 1: Development, Nutrition and Reproduction. Chapman and Hall, London, 1992.

[11] Luana Cristina Farnesi, Ademir Jesus Martins, Denise Valle, and Gustavo Lazzaro Rezende. Embryonic development of *Aedes aegypti* (diptera: Culicidae): influence of different constant temperatures. Memórias do Instituto Oswaldo Cruz, 104(1):124–126, 2009.

[12] Frank C. Tenywa, Jeremiah J. Musa, Revocatus M. Musiba, Johnson K. Swai, Ahmad B. Mpelepele, Fredros O. Okumu, and Marta F. Maia. Sugar and blood: the nutritional priorities of the dengue vector, *Aedes aegypti*. Parasites & Vectors, 17, 2024. doi:10.1186/s13071-023-06093-5.

[13] Jose A. Martinez-Ibarra, Mario H. Rodriguez, Juan I. Arredondo-Jimenez, and Boaz Yuval. Influence of plant abundance on nectar feeding by *Aedes aegypti* (Diptera: Culicidae) in southern Mexico. Journal of Medical Entomology, 34(6):589–593, 1997.

[14] D. A. Focks, D. G. Haile, E. Daniels, and G. A. Mount. Dynamic life table model for *Aedes aegypti* (diptera: Culicidae): Analysis of the literature and model development. Journal of Medical Entomology, 30(6):1003–1017, 1993.

[15] Cristian M. Di Battista, Raúl E. Campos, and Sylvia Fischer. Immature survival and female longevity of *Aedes aegypti* under natural winter conditions in the temperate region of argentina. Acta Tropica, 261:107507, 2025. doi:10.1016/j.actatropica.2024.107507.

[16] Elizabet L. Estallo, Rachel Sippy, Anna M. Stewart-Ibarra, Marta G. Grech, Elisabet M. Benitez, Francisco F. Ludueña-Almeida, Mariela Ainete, Maria Frias-Cespedes, Michael Robert, Moory M. Romero, and Walter R. Almirón. A decade of arbovirus emergence in the temperate southern cone of south america: dengue, *Aedes aegypti* and climate dynamics in córdoba, argentina. Heliyon, 2020.

[17] Carola Soria, Liliana B. Crocco, Marta G. Grech, Anna Stewart-Ibarra, and Walter R. Almirón. Habitat characteristics that favour the presence of *Aedes aegypti* (Diptera: Culicidae) in households in the city of Córdoba, a temperate area of Argentina. Parasites & Vectors, 2025. doi:10.1186/s13071-025-07114-1.

[18] Elizabet L. Estallo, María Soledad López, Francisco Ludeña-Almeida, Magali I. Madelón, Federico Layún, and Michael A. Robert. Increased risks of mosquito-borne disease emergence in temperate regions of South America. The Lancet Regional Health – Americas, 40:100946, 2024. doi:10.1016/j.lana.2024.100946.

[19] Alexander T. Ciota, Amy C. Matacchiero, A. Marm Kilpatrick, and Laura D. Kramer. The effect of temperature on life history traits of *Culex* mosquitoes. Journal of Medical Entomology, 51(1):55–62, 2014. doi:10.1603/ME13003.

[20] Nnaemeka F. Ezeakacha and Donald A. Yee. The role of temperature in affecting carry-over effects and larval competition in the globally invasive mosquito *Aedes albopictus*. Parasites & Vectors, 12(1):123, 2019. doi:10.1186/s13071-019-3391-1.

[21] Michelle V. Evans, Justine C. Shiau, Nicole Solano, Melinda A. Brindley, John M. Drake, and Courtney C. Murdock. Carry-over effects of urban larval environments on the transmission potential of dengue-2 virus. Parasites & Vectors, 11(1):426, 2018. doi:10.1186/s13071-018-3013-3.

[22] Marcelo Otero, Hernán G. Solari, and Nicolás Schweigmann. A stochastic population dynamics model for *Aedes Aegypti* : Formulation and application to a city with temperate climate. Bulletin of Mathematical Biology, 68(8):1945–1974, 2006. doi:10.1007/s11538-006-9067-y.

[23] Marcelo Otero, Nicolás Schweigmann, and Hernán G. Solari. A stochastic spatial dynamical model for *Aedes aegypti*. Bulletin of Mathematical Biology, 70(5):1297–1325, 2008. doi:10.1007/s11538-008-9300-y.

[24] H. M. Yang, M. L. G. Macoris, K. C. Galvani, M. T. M. Andrighetti, and D. M. V. Wanderley. Assessing the effects of temperature on the population of *Aedes aegypti*, the vector of dengue. Epidemiology and Infection, 137(8):1188–1202, 2009. doi:10.1017/S0950268809002040.

[25] M. I. Simoy, M. V. Simoy, and G. A. Canziani. The effect of temperature on the population dynamics of *Aedes aegypti*. Ecological Modelling, 314:100–110, 2015. doi:10.1016/j.ecolmodel.2015.07.007.

[26] Morgan H. Jackson. Investigating the temperature effects on *Aedes aegypti* and dengue virus in central argentina: Perspectives from mathematical modeling, 2025. VCU Scholars Compass. doi:10.25772/NZFF-9383.

[27] Li Juan, Fan Guihong, Zhang Xianghong, and Zhu Huaiping. A two-stage model with distributed delay for mosquito population dynamics. Journal of Dynamics and Diflerential Equations, pages 1–24, 2025.

[28] Shigui Ruan, Dongmei Xiao, and John C. Beier. On the delayed ross-macdonald model for malaria transmission. Bulletin of Mathematical Biology, 70(4):1098–1114, 2008.

[29] Xiunan Wang and Xingfu Zou. Threshold dynamics of a temperature-dependent stage-structured mosquito population model with nested delays. Bulletin of Mathematical Biology, 80(7):1962–1987, 2018.

[30] K. L. Cooke, P. van den Driessche, and X. Zou. Interaction of maturation delay and nonlinear birth in population and epidemic models. Journal of Mathematical Biology, 39:332–352, 1999.

[31] H. Wan and H. Zhu. The impact of resource and temperature on malaria transmission. Journal of Biological Systems, 20(3):285–302, 2012.

[32] H. Wan and H. Zhu. A new model with delay for mosquito population dynamics. Mathematical Biosciences and Engineering, 11(6):1395–1410, 2014.

[33] David A. Ewing, Christina A. Cobbold, Bethan V. Purse, Miles A. Nunn, and Steven M. White. Modelling the effect of temperature on the seasonal population dynamics of temperate mosquitoes. Journal of Theoretical Biology, 400:65–79, 2016. doi:10.1016/j.jtbi.2016.04.008.

[34] Elizabet L. Estallo, Francisco F. Ludueña-Almeida, María V. Introini, Mario Zaidenberg, and Walter R. Almirón. Weather variability associated with *Aedes (Stegomyia) aegypti* (dengue vector) oviposition dynamics in northwestern argentina. PLoS ONE, 2015.

[35] María Sol De Majo, Pedro Montini, and Sylvia Fischer. Egg hatching and survival of immature stages of *Aedes aegypti* (diptera: Culicidae) under natural temperature conditions during the cold season in buenos aires, argentina. Journal of Medical Entomology, 54:106–113, 2017.

[36] Elizabet L Estallo, María Soledad López, Francisco Ludueña-Almeida, Magali I Madelón, Federico Layún, and Michael A Robert. Increased risks of mosquito-borne disease emergence in temperate regions of south america. The Lancet Regional Health–Americas, 40, 2024.

[37] Instituto Nacional de Estadística y Censos (INDEC). Censo nacional de población, hogares y viviendas 2022. https://www.indec.gob.ar, 2023. Argentina. Accessed XX Month 2026.

[38] Elisabet M. Benitez, Florencia Sangermano, Francisco F. Ludueña-Almeida, Walter R. Almirón, and Elizabet L. Estallo. *Aedes aegypti* in the city of córdoba: spatial distribution and habitat suitability drivers. The Journal of Climate Change and Health, 25:100550, 2025. doi:10.1016/j.joclim.2025.100550.

[39] Michael A. Robert, Rebecca C. Christofferson, Paula D. Weber, and Helen J. Wearing. Temperature impacts on dengue emergence in the united states: Investigating the role of seasonality and climate change. Epidemics, 28:100344, 2019.

[40] María Soledad López, Andrés A. Gómez, Gabriela V. Müller, Elisabet Walker, Michael A. Robert, and Elizabet L. Estallo. Relationship between climate variables and dengue incidence in Argentina. Environmental Health Perspectives, 131(5):057008, 2023. doi:10.1289/EHP11616.

[41] Servicio Meteorológico Nacional. Descarga de datos. https://www.smn.gob.ar/descarga-de-datos, 2026. Argentina. Accessed 6 August 2026.

[42] Lauren B. Carrington, M. Veronica Armijos, Louis Lambrechts, Christopher M. Barker, and Thomas W. Scott. Effects of fluctuating daily temperatures at critical thermal extremes on *Aedes aegypti* life-history traits. PLoS ONE, 8(3):e58824, March 2013. doi:10.1371/journal.pone.0058824.

[43] Erin A Mordecai, Jamie M Caldwell, Marissa K Grossman, Catherine A Lippi, Leah R Johnson, Marco Neira, Jason R Rohr, Sadie J Ryan, Van Savage, Marta S Shocket, et al. Thermal biology of mosquito-borne disease. Ecology letters, 22(10):1690–1708, 2019.

[44] Karin Lebl, Katharina Brugger, and Franz Rubel. Predicting *Culex pipiens/restuans* population dynamics by interval lagged weather data. Parasites & Vectors, 6:129, 2013. doi:10.1186/1756-3305-6-129.

[45] Marta G. Grech, Francisco Ludueña-Almeida, and Walter R. Almirón. Bionomics of Aedes aegypti subpopulations (Diptera: Culicidae) from Argentina. Journal of Vector Ecology, 35(2):277–285, December 2010. doi:10.1111/j.1948-7134.2010.00083.x.

[46] Yijun Lou and Xiao-Qiang Zhao. A climate-based malaria transmission model with structured vector population. SIAM Journal on Applied Mathematics, 70(6):2023–2044, 2010. doi:10.1137/080744438.

[47] Priscilla Cailly, Annelise Tran, Thomas Balenghien, Grégory L’Ambert, Céline Toty, and Pauline Ezanno. A climate-driven abundance model to assess mosquito control strategies. Ecological Modelling, 227:7–17, 2012. doi:10.1016/j.ecolmodel.2011.10.027.

[48] Jean-François Brière, Pierre Pracros, Alain-Yves Le Roux, and Jean-Sebastien Pierre. A novel rate model of temperature-dependent development for arthropods. Environmental Entomology, 28(1):22–29, 1999. doi:10.1093/ee/28.1.22.

[49] Oliver J. Brady, Michael A. Johansson, Carlos A. Guerra, Samir Bhatt, Nick Golding, David M. Pigott, Hélène Delatte, Marta G. Grech, Paul T. Leisnham, Rafael Maciel-de Freitas, et al. Modelling adult *Aedes aegypti* and *Aedes albopictus* survival at different temperatures in laboratory and field settings. Parasites & Vectors, 6(1):351, 2013. doi:10.1186/1756-3305-6-351.

[50] Michael A. Robert, Daniela T. Tinunin, Elisabet M. Benitez, Francisco F. Ludueña-Almeida, Moory Romero, Anna M. Stewart-Ibarra, and Elizabet L. Estallo. Arbovirus emergence in the temperate city of Córdoba, Argentina, 2009–2018. Scientific Data, 6(1):276, 2019. URL: https://www.nature.com/articles/s41597-019-0295-z, doi:10.1038/s41597-019-0295-z.

[51] Joanna M. Reinhold, Claudio R. Lazzari, and Chloé Lahondère. Effects of the environmental temperature on *Aedes aegypti* and *Aedes albopictus* mosquitoes: A review. Insects, 9(4):158, December 2018. doi:10.3390/insects9040158.

[52] Lauren B. Carrington, Stephanie N. Seifert, Neil H. Willits, Louis Lambrechts, and Thomas W. Scott. Large diurnal temperature fluctuations negatively influence *Aedes aegypti* (Diptera: Culicidae) life-history traits. Journal of Medical Entomology, 50(1):43–51, January 2013. doi: 10.1603/ME11242.

[53] Louis Lambrechts, Krijn P. Paaijmans, Thanyalak Fansiri, Lauren B. Carrington, Laura D. Kramer, Matthew B. Thomas, and Thomas W. Scott. Impact of daily temperature fluctuations on dengue virus transmission by *Aedes aegypti*. Proceedings of the National Academy of Sciences, 108(18):7460–7465, May 2011. doi:10.1073/pnas.1101377108.

[54] Josef Zapletal, Madhav Erraguntla, Zach N. Adelman, Kevin M. Myles, and Mark A. Lawley. Impacts of diurnal temperature and larval density on aquatic development of *Aedes aegypti*. PLoS ONE, 13(3):e0194025, March 2018. doi:10.1371/journal.pone.0194025.

[55] Martha C. Domínguez, Francisco F. Ludueña-Almeida, and Walter R. Almirón. Dinámica poblacional de *Aedes aegypti* (Diptera: Culicidae) en Córdoba Capital. Revista de la Sociedad Entomológica Argentina, 59(1–4):41–50, 2000. URL: https://ri.conicet.gov.ar/handle/11336/67243.

[56] R. A. Marinho, E. B. Beserra, M. A. Bezerra-Gusmão, V. S. Porto, R. A. Olinda, and C. A. C. dos Santos. Effects of temperature on the life cycle, expansion, and dispersion of *Aedes aegypti* (diptera: Culicidae) in three cities in paraiba, brazil. Journal of Vector Ecology, 41, 2016.

[57] Zsolt Ugray, Leon Lasdon, John C. Plummer, Fred Glover, James Kelly, and Rafael Martí. Scatter search and local nlp solvers: A multistart framework for global optimization. INFORMS Journal on Computing, 19(3):328–340, 2007.

[58] The MathWorks Inc. Global optimization toolbox. Natick, Massachusetts, 2024. MATLAB version R2024a.

[59] Alejandro F. Villaverde, Fabian Fröhlich, Daniel Weindl, Jan Hasenauer, and Julio R. Banga. Benchmarking optimization methods for parameter estimation in large kinetic models. Bioinformatics, 35(5):830–838, 2019. doi:10.1093/bioinformatics/bty736.

[60] Kenneth P. Burnham and David R. Anderson. Model selection and multimodel inference: A practical information-theoretic approach, 2002.

[61] Clifford M. Hurvich and Chih-Ling Tsai. Regression and time series model selection in small samples. Biometrika, 76(2):297–307, 1989. doi:10.1093/biomet/76.2.297.

[62] Wendi Wang and Xiao-Qiang Zhao. Threshold dynamics for compartmental epidemic models in periodic environments. Journal of Dynamics and Differential Equations, 20(3):699–717, 2008.

[63] Nicolas Bacaër and Souad Guernaoui. The epidemic threshold of vector-borne diseases with seasonality: the case of cutaneous leishmaniasis in Chichaoua, Morocco. Journal of Mathematical Biology, 53(3):421–436, 2006. doi:10.1007/s00285-006-0015-0.

[64] Nicolas Bacaër and El Hadi Ait Dads. Genealogy with seasonality, the basic reproduction number, and the influenza pandemic. Journal of Mathematical Biology, 62(5):741–762, 2011. doi:10.1007/s00285-010-0354-8.

[65] P. van den Driessche and James Watmough. Reproduction numbers and sub-threshold endemic equilibria for compartmental models of disease transmission. Mathematical Biosciences, 180(1–2):29–48, 2002. doi:10.1016/S0025-5564(02)00108-6.

[66] Drew Posny and Jin Wang. Computing the basic reproductive numbers for epidemiological models in nonhomogeneous environments. Applied Mathematics and Computation, 242:473–490, 2014. doi:10.1016/j.amc.2014.05.079.

[67] Andrea Arévalo-Cortés, Yurany Granada, David Torres, and Omar Triana-Chavez. Differential hatching, development, oviposition, and longevity patterns among colombian *Aedes aegypti* populations. Insects, 13(6):536, 2022.

[68] E. Quispe, A. Carbajal, J. Gozzer, and B. Moreno. Ciclo biológico y tabla de vida de *Aedes aegypti*, en laboratorio: Trujillo (perú), 2014. Revista Rebiolest, 3:91–101, 2015.

[69] M. M. Sowilem, H. A. Kamal, and E. I. Khater. Life table characteristics of *Aedes aegypti* (diptera: Culicidae) from saudi arabia. Tropical Biomedicine, 30(2):301–314, 2013.

[70] Gaurav Sharma, Zainab Khan, Deepanker Das, Surya Singh, Samradhi Singh, Manoj Kumar, R. R. Tiwari, and Devojit Kumar Sarma. Thermal influence on development and morphological traits of *Aedes aegypti* in central india and its relevance to climate change. Parasites & Vectors, 18:279, 2025.

[71] Joceline Lega, Heidi E. Brown, and Roberto Barrera. *Aedes aegypti* (diptera: Culicidae) abundance model improved with relative humidity and precipitation-driven egg hatching. Journal of Medical Entomology, 54(5):1375–1384, 2017.

[72] P. J. H. Sharpe and D. W. DeMichele. Reaction kinetics of poikilotherm development. Journal of Theoretical Biology, 64:649–670, 1977.

[73] D. A. Focks, D. G. Haile, E. Daniels, and G. A. Mount. Dynamic life table model for *Aedes aegypti* (diptera: Culicidae): Simulation results and validation. Journal of Medical Entomology, 30(6):1018–1028, 1993.

[74] Joel J. Brown, Mercedes Pascual, Michael C. Wimberly, Leah R. Johnson, and Courtney C. Murdock. Humidity—the overlooked variable in the thermal biology of mosquito-borne disease. Ecology Letters, 26(7):1029–1049, 2023. doi:10.1111/ele.14228.

[75] Courtney C. Murdock, Michelle V. Evans, Taylor D. McClanahan, Kerri L. Miazgowicz, and Blanka Tesla. Fine-scale variation in microclimate across an urban landscape shapes variation in mosquito population dynamics and the potential of Aedes albopictus to transmit arboviral disease. PLOS Neglected Tropical Diseases, 11(5):e0005640, 2017. doi:10.1371/journal.pntd.0005640.

[76] Carola Soria, Liliana Beatriz Crocco, Marta Gladys Grech, Anna Stewart-Ibarra, and Walter Ricardo Almirón. Habitat characteristics that favour the presence of Aedes aegypti (Diptera: Culicidae) in households in the city of Córdoba, a temperate area of Argentina. Parasites & Vectors, 18(1):487, 2025. doi:10.1186/s13071-025-07114-1.

[77] J. Vansickle. Attrition in distributed delay models. *IEEE Transactions on Systems*, Man, and Cybernetics, 7:635–638, 1977.

